# Advancing skin tumor diagnostics with DNA methylation-based classification

**DOI:** 10.64898/2026.12.08.26369944

**Authors:** Ferdinand Toberer, Fuat Kaan Aras, Martin Sill, David E. Reuß, Natalie Jäger, Tereza Lausova, Yanghao Hou, Holger A. Haenssle, Wolfgang Hartschuh, Julia K. Winkler, Alexandra Liebmann, Christopher Schroeder, Paul G. Kemps, Pancras C.W. Hogendoorn, Jean-François Emile, Klaus G. Griewank, Dirk Schadendorf, Benjamin Goeppert, Zied Abdullaev, Maxime Battistella, Nicolas Macagno, Pierre Sohier, Philipp Jurmeister, Maysa Al-Hussaini, George Jour, Uta E. Flucke, Ines B. Brecht, Thomas Mentzel, Elke Pfaff, Romain Appay, Stephan Forchhammer, Jürgen Hench, Christian Vokuhl, Kenneth D. Aldape, Markku Miettinen, Daniel Schrimpf, Matija Snuderl, Stefan M. Pfister, David T.W. Jones, David Capper, Felix Sahm, Alexander Enk, Guido Reifenberger, Julia Reifenberger, Thibault Kervarrec, Andreas von Deimling

## Abstract

DNA methylation-based classification has recently proven to substantially impact precision diagnosis of brain tumors and sarcomas. Here we explore this approach for the evaluation of skin tumors. We aimed to generate a methylation-pattern based landscape defining DNA methylation classes for skin tumors and to develop a classifier model. In a multicenter, retrospective study, we investigated genome-wide DNA methylation patterns in 1,546 benign and malignant skin tumors belonging to 72 distinct cutaneous and subcutaneous tumor entities. DNA methylation patterns of skin tumors revealed a detailed landscape with 49 distinct tumor methylation classes that clearly separate morphologically defined entities. Performance of the skin tumor classifier v10.1 was validated employing an independent cohort of 274 tumors. Employing a stringent cut-off value of > 0.9 for the well-calibrated, probabilistic classifier score, a prediction was reached in 66% of cases of which 95% matched the histological diagnoses. Reducing the calibrated score to > 0.7 resulted in a prediction rate of 77% with 91% of predictions matching. While major tumor groups are included, our cohort did not comprise all skin tumor entities. DNA methylation patterns are tumor type-specific and may be used for classifying tumors lacking or sharing morphological features, thereby supporting precise classification.

## Introduction

Human skin comprises many different cell types that vary in abundance during lifespan. Cutaneous and subcutaneous tumors are highly diverse in their origin, presentation, and clinical course. They may arise from ectodermal, neuroectodermal hematopoietic or mesenchymal cells in the epidermis, dermis and subcutis. Certain tumor types exhibit morphological similarities, yet necessitate precise diagnostic differentiation due to their divergent clinical prognoses. Canonical diagnosis of skin tumors involves macroscopic, histological and recently, molecular analyses. So far, molecular analyses focus on the detection of typical point mutations, pathognomonic gene fusions or copy number profiles ^1^. The DNA methylation landscape of skin tumors has not yet been systematically analyzed.

DNA methylation profiles of tumor cells have been shown to represent a stable molecular memory of the differentiation status at the time of tumor initiation. Moreover, much of the DNA methylation profile is maintained throughout the course of tumor development and progression ^2^. Therefore; DNA methylation profiling is a suitable technique for tumor classification purposes, as it has been demonstrated for primary central nervous system (CNS) tumors ^3–5^ and sarcomas ^6–8^. In fact, DNA methylation-based tumor classification has become a central tool for the classification of CNS tumors ^9^. In order to provide a detailed landscape of the DNA methylation profiles of a wide spectrum of benign and malignant skin tumors including epithelial, mesenchymal, melanocytic, and adnexal neoplasms, we examined cutaneous tumors comprising 72 different histology-defined tumor types. We intended to explore whether the different types of skin tumors can be distinguished from each other by their tumor type-specific methylation profiles.

## Results

### Skin tumor reference cohort and methylation classes

The final reference set used to train the classifier following a nested cross-validation approach was based on DNA methylation data from 1,588 samples including 977 epithelial and melanocytic tumors of the skin, 444 mesenchymal tumors, 125 hematopoietic tumors, 17 skin controls and 25 peripheral blood cell controls. The set includes 72 different tumor types and two control groups. Altogether, 51 different methylation classes were included in the skin tumor classifier (Supplementary Figure 3). Tumor groups, abbreviations, numbers and methylation classes are listed in supplementary table 1. Class descriptions are provided in supplementary table 2.

### Methylation classes comprising several tumor entities

Several tumor types could not be distinguished clearly from each other based on their DNA methylation profiles. These were combined to single methylation classes (mc). Several of these methylation classes containing two or more entities were expected because they compiled tumor types assumed to be closely related to each other such as atypical fibroxanthoma and pleomorphic dermal sarcoma forming mc AFX/PDS^10^. Likewise, angioleiomyoma and myopericytoma formed mc ALMO_P/MPC, dermatofibroma and atypical fibrous histiocytoma gave rise to mc DF/ATFH and juvenile xanthogranuloma and adult xanthogranuloma to mc JXG/AXG. A similar methylation profile was also observed for epithelioid hemangioendothelioma and retiform hemangioendothelioma which were combined to mc EHE/EHR. Histiocytic sarcoma formed two methylation groups HS_A and HS_B which were combined to mc HS. Methylation profiles from keratoacanthoma, Bowen disease, cutaneous squamous cell carcinoma and porocarcinoma clustered together and, therefore, were combined to a single mc KAT/BOWCA/SCC/POROCA. Cutaneous melanoma, mucosal melanoma and desmoplastic melanoma were combined to mc MEL/MELMUC/MELDES. Cutaneous myxofibrosarcoma and undifferentiated pleomorphic sarcomas formed the mc MFS/UPS. Melanocytoma and uveal melanoma together were combined in mc MLCT/MELUV. Melanocytoma have been separated into multiple groups including PRKAR1A-inactivated PEM, BAP1-inactivated melanocytoma and WNT-activated deep penetrating/plexiform melanocytoma. The present series has not been completely analyzed for the alterations underlying this grouping. However, all melanocytoma form a very homogenous methylation group allowing for joint consideration in a methylation pattern driven grouping approach. Among peripheral nerve sheath tumors, the cutaneous neurofibroma and the plexiform neurofibroma comprised mc NF/NFplex and schwannoma and nerve sheath myxoma comprised mc SWN/MYX_N. Further, melanocytic nevus, dysplastic nevus and congenital nevus shared a related methylation profile resulting in the mc NV/NVCON/NVDYS. Sebaceoma, sebaceous adenoma and sebaceous carcinoma shared features in their DNA methylation profiles and thus were pooled to mc SEBCEO/SEBAD/SEBCA. Spitz nevus, atypical Spitz tumor and Spitz melanoma together formed the mc SPIZTNV/SPITZATYP/SPITZMEL. Among tumors with follicular differentiation trichilemmoma and the variant of proliferating trichilemmal tumor combined to mc TRCHILM/PRTRICHILM, and trichoblastoma and trichofolliculoma to mc TRCHOBL/TRCHFOL. An overview UMAP depiction is provided in figure 1.

**Figure 1.**
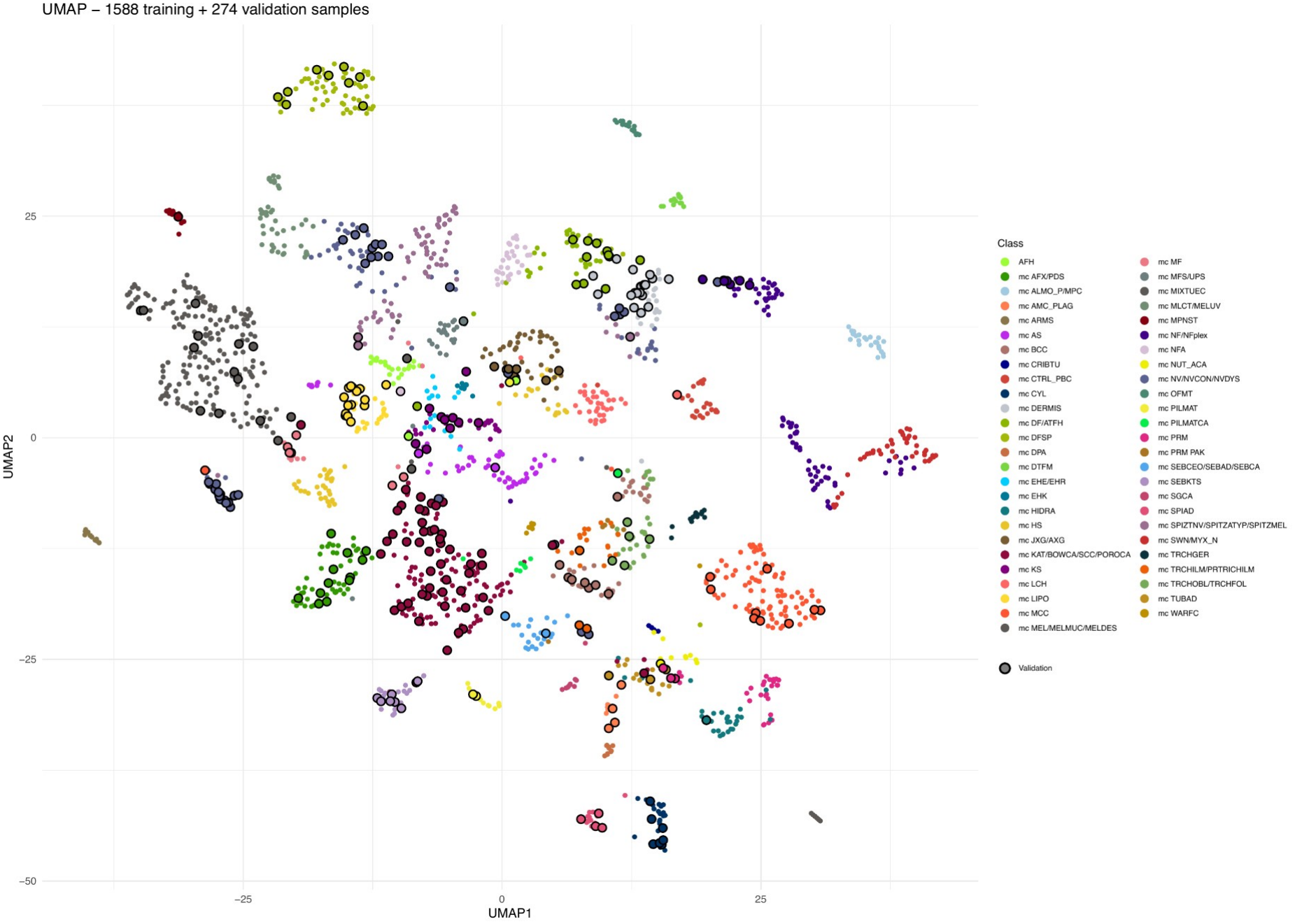
DNA methylation landscape of cutaneous and subcutaneous tumors. UMAP dimensionality reduction of genome-wide DNA methylation profiles of 1,588 reference samples (51 methylation classes) and 274 independent validation samples. Validation samples (black outlines) are colored by classifier prediction and cluster with their predicted reference groups.

### Rare and novel tumor groups

UMAP depiction and the skin classifier both could discern rare and novel tumor groups. Tumors diagnosed as adnexal NUT-carcinoma ^11^ formed the distinct mc NUT_ACA and the rare poromas with PAK fusion (mc PRM_PAK) could be separated from poromas without this alteration (mc PRM). Digital papillary adenocarcinoma (mc DPA) and eccrine mixed tumor (mc MIXTUEC) formed very distinctive methylation classes^12^. A recently described novel tumor group, the WNT/beta-catenin activated rosette forming carcinoma (WARFC) ^13^ also formed a clearly separated methylation class. Likewise, the cribriform tumor ^14^ exhibited a characteristic methylation profile, in addition to highly recurrent losses of the 6q and 9q chromosomal arms, which distinguished this tumor type from differential diagnoses such as tubular adenoma.

### Development of a skin tumor classifier

Using the skin tumor reference set, we trained a Random Forest classification model following the established framework previously employed for human brain tumors^2^ and sarcomas^5^, selecting the 10,000 most informative CpG probes and applying a ridge-penalized multinomial logistic regression model for score calibration. To prevent selection bias, the performance estimates come from a five-fold nested cross-validation in which the probe selection was repeated within each training fold. A confidence threshold of 0.9 was defined for methylation class (mc) assignment.

Well-calibrated prediction scores are essential for clinical decision-making, as they ensure that a reported confidence value reflects the true probability of a correct classification. For instance, a calibrated score of 0.9 indicates a 90% likelihood that the predicted class is correct, enabling pathologists and clinicians to reliably interpret and act on individual predictions. Calibration quality was assessed using the Brier score, which quantifies the agreement between predicted probabilities and observed outcomes, with values closer to zero indicating superior calibration. The Skin Tumor Classifier achieved a Brier score of 0.106, indicating good calibration performance.

Cross-validation revealed that misclassifications predominantly occurred between two sets of closely related methylation classes: mc NF and mc NFPLEX on the one hand, and mc NV, mc NVCON and mc NVDYS on the other hand. Given the close biological relationships within each set, mc NF and mc NFPLEX were combined into mc NF/NFPLEX. When assigning each sample to the class with the highest calibrated score, regardless of whether it reached the 0.9 confidence threshold, the classifier achieved an overall accuracy of 93.3% after these merges.

### Summary (sum) CNV plots

CNV plots for all members of a mc were combined yielding a summary sumCNV plot. The sumCNV plots provide an overview on frequency of chromosomal gains or losses for each mc and are compiled in supplementary Figure 4.

### Melanocytic tumors

NV, NVCON and NVDYS clustered together and were combined to mc NV/NVCON/NVDYS. The number of chromosomal alterations was low in all three tumor types (supplementary Figure 4) and recurrent homozygous deletions or gene amplifications were not observed.

SPITZNV/SPITZATYP/SPITZMEL were combined to a single methylation class. SumCNV and CNVL showed an increase of alterations from mc SPITZNV to mc SPITZATYP and to mc SPITZMEL (supplementary Figures 4 and 5). While individual SPITZNV typically exhibited very few chromosomal alterations SPITZATYP averaged more alterations with losses of chromosomal arms 9p and 9q being most frequent in SPITZATYP and SPITZMEL (supplementary table 4 and supplementary figure 5). The number of alterations was even higher in SPITZMEL again with frequent 9p and 9q deletions, and additionally frequent involvement of 6q. Homozygous deletions of the *CDKN2A/B* gene locus were seen in the CNV plots of 3/28 SPITZATYP and 3/21 SPITZMEL but not in SPITZNV (supplementary figure 5).

MEL, MELDES and MELMUC formed a common methylation cluster. In comparison to mc NV/NVCON/NVDYS and mc SPITZNV/SPITZATYP/SPITZMEL genomic instability was high. Mc MELDES differed from the other melanoma groups by exhibiting a low proportion of 8q, 20p and 20q gains. Homozygous deletion of CDKN2A/B and amplification of MDM2 and other genes was more frequent in mc MEL than in mc MELDES (supplementary table 5).

### Validation of the skin tumor classifier

Validation of the skin tumor classifier was performed using an independent series of 274 skin tumors from an institution that did not contribute to the training set. Samples were defined as within classifier scope (eligible) if their histopathological diagnosis aligned with one of the tumor (sub-)classes included in the skin classifier reference cohort. Six cases were deemed ineligible because five angiolipoma and one hidradenocarcinoma belonged to entities the classifier was not trained for. Prior to analyses, all datasets had to pass stringent quality checks. One of the non-eligible cases exhibited quality-relevant values below our described threshold, resulting in a total of 268 cases passing all quality metrics.

Valid predictions were defined as achieving or exceeding the threshold of 0.9 for the calibrated score. A valid prediction was reached for 179/268 (67%) of the cases. In matched valid predictions the classifier prediction matches the original histopathological diagnosis. This was observed in 164/179 (92%) of cases.

The 15 cases with a valid prediction deviating from the initial diagnosis were re-reviewed. Upon reevaluation, 6 cases previously considered eligible were now deemed ineligible (supplementary table 3). In one case the initial diagnosis was revised, resulting in a matched diagnosis. Thus, a valid prediction was reached for 173/262 (66%) of cases and a matching prediction was observed in 165/173 (95%) of cases.

Employing a lower threshold of 0.7 for calibrated scores the number of predictions increased to 203/262 (77%) and the number of matched valid predictions amounted to 185/203 (91%). The trade-off between prediction rate and accuracy across score thresholds is shown in figure 2C.

**Figure 2.**
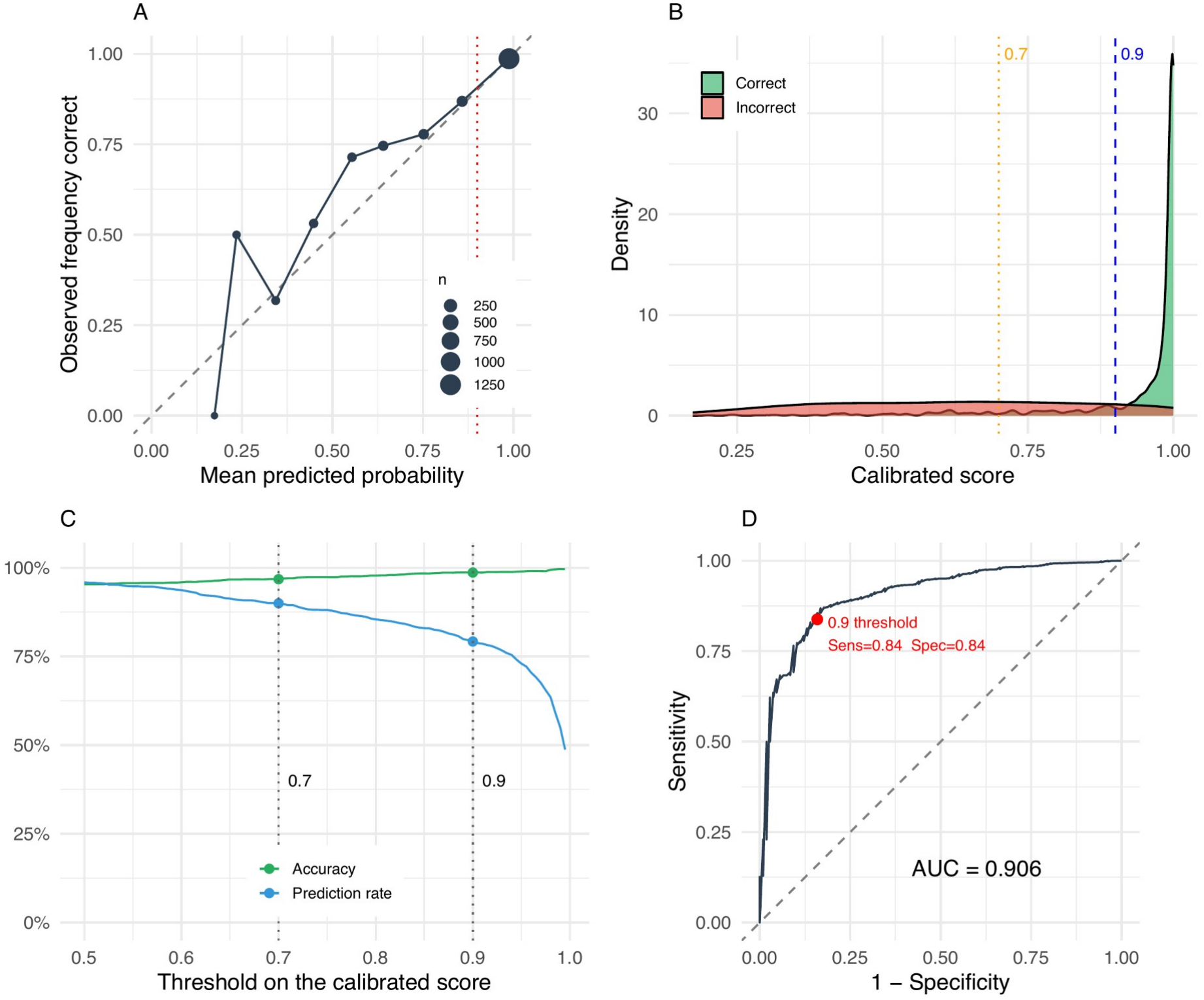
Classifier performance from 5-fold nested cross-validation. The probes were selected within each training fold. (A) Calibration plot showing observed classification accuracy versus mean predicted probability. The dotted red line indicates the 0.9 score threshold. (B) Density distribution of calibrated scores for correctly and incorrectly classified samples. Dashed and dotted lines indicate the 0.9 and 0.7 score thresholds, respectively. (C) Prediction rate and accuracy as a function of score threshold. (D) Receiver operating characteristic curve for the binarized classification task (correct versus incorrect prediction). The 0.9 threshold is marked; AUC = 0.906.

High tumor cell content positively correlated with a higher classifier prediction score. We observed a close to linear increase of prediction numbers with rising calculated tumor cell contents. (Supplementary Figure 6A). In contrast, the likelihood for a confident classifier prediction to match the original histopathological diagnosis is less dependent on tumor cell content. Here a plateau for valid predictions was observed for samples exceeding 30% of calculated tumor cell content (Supplementary Figure 6B). All cases from the validation set are listed in supplementary Table 3.

## Discussion

DNA methylation profiling revealed distinct molecular groups among human skin tumors. Based on these profiles, a classification model termed the “Skin Tumor Classifier” was trained. Access to the Skin Tumor Classifier is provided on the https://epignostix.com webpage. Generation of methylation data can be performed employing robust platforms which have been previously employed for the development of CNS and sarcoma classifiers ^3,6^. DNA-methylation data from other sources do not preclude using the skin tumor classifier, however will need some additional pre-processing ^15,16^.

A central feature of the classifier model is its capability of distinguishing preestablished tumor groups. This results in sharpening the focus of features related to lineage rather than to malignancy of the tested samples. The reason may be that mechanisms involved in malignant progression are common to many tumor types making them less likely to emerge as differentiating features in the development of a classifier. This implies that tumors with a presumed common origin such as Spitz nevus, atypical Spitz tumor and Spitz melanoma, AFX and PDS or keratoacanthoma and cutaneous squamous cell carcinoma will not be clearly distinguished by such approach. For this reason, 16 of the 49 tumor methylation classes comprise two or more histological tumor types which in most instances have a related origin. However, this might be very well subject to change in future versions, which will likely be built on more tumor types and a higher number of reference tumors for each type. Nevertheless, the differences in origin strongly distinguish these combined tumor methylation classes from their morphological mimics.

Intense research has been conducted regarding clinical, morphological and molecular aspects of Spitz nevus, atypical Spitz tumor and Spitz melanoma. With Spitz nevus on the benign and Spitz melanoma on the malignant side of a morphologic and molecular continuum, these lesions need to be separated from canonical cutaneous non-Spitz melanoma. However, histological classification has been subject to intense debate and so far, is not satisfactory ^17–19^. Molecular analyses uncovered diagnostically useful findings on two levels: i) mutations, namely fusions involving ALK, NTRK ROS and other genes are present in different frequencies in SPIZTNV/SPITZATYP/SPITZMEL and non-Spitz melanomas;^20,21^ ii) Spitz tumors differed in their DNA methylation profile from melanomas;^22^ and iii) the genomic stability varies among these lesions with virtually absent gross genomic alterations in Spitz nevi, a lower level of instability in atypical Spitz tumors and Spitz melanoma contrasted by very high instability in cutaneous melanomas ^23–25^. Our results are in very good agreement with previous observations. While gene fusions were not systematically analyzed in the entire series, 7 of the Spitz tumors carried *ALK* fusions, 3 carried fusions involving *NTRK* genes, 2 fusions involving *ROS1* and one involving *MAP3KA*. The methylation pattern of mc SPIZTNV/SPITZATYP/SPITZMEL is highly distinct from that of non-Spitz cutaneous melanoma, desmoplastic melanoma and mucosal melanoma (Figure 1). This offers a direct methylation pattern-based approach for separating Spitz nevus, atypical Spitz tumor and Spitz melanoma from non-Spitz melanomas. In our series, Spitz nevus, atypical Spitz tumor and spitz melanoma exhibited a similar methylation pattern and, therefore, were combined to the single methylation class mc SPIZTNV/SPITZATYP/SPITZMEL. Likewise, our data on copy number variations are in line with previous studies demonstrating low copy number alterations in Spitz tumors but higher numbers in Spitz melanoma. Our data support separating Spitz tumors from non-Spitz melanoma types based on their respective DNA methylation patterns. For separating the tumor types within mc SPIZTNV/SPITZATYP/SPITZMEL the number of chromosomal alterations is useful as has previously been demonstrated ^26^.

Robust and simple protocols for array-based DNA methylation analysis are readily available, and the procedure can be completed within one week. Tumor classification can be performed with DNA extracted from FFPE tissue samples without compromising specificity or sensitivity compared to fresh frozen tissue samples. DNA methylation-based skin tumor annotation matches well with histological evaluation. Clinical relevance may be attained especially in the evaluation of melanocytic lesions and the identification of rare and novel tumor types. For example, the skin tumor classifier may assist in separating tumors of the Spitz lesion family from other nevi or from malignant melanoma (with morphology mimicking Spitz-tumors). Also, several rare or novel tumor types are recognized by the skin tumor classifier including WARFC, the adnexal NUT-carcinoma, PAK-fused poroma and others. It can be expected that the scope of lesions recognized by this approach will increase over time, similar to the expansion experienced for the CNS tumor ^5^ and the sarcoma ^8^ classifiers.

However, there are several factors frequently encountered in skin tumors which complicate sampling of optimal tumor tissue. One drawback is the frequent superficially spreading nature of cutaneous tumors rendering the selection of suitable tissue a difficult task. Likewise, the high amount of intra- or peritumoral lymphocytic infiltration aggravates the isolation of suitable DNA samples enriched for tumor cell DNA. Many cutaneous tumors become manifest at stages that are histologically characterized by sparse infiltration of tumor cells into epidermis and dermis. Some tumor types such as pilomatricoma harbor highly diagnostic features such as ghost cells, which due to lack of a nucleus and DNA cannot contribute to a DNA methylation-based classification approach. In fact, in our series the pilomatricoma were among the most frequent tumors evading a prediction due to low tumor DNA content. While these special conditions can be well dealt with by microscopy, the topically blind approach of many molecular approaches may result in misinterpretation. On the other hand, miniaturization of the tissue demands and the development of deconvolution algorithms are likely to help overcome these restrictions. We expect this tool to improve in prediction accuracy based on the expansion of the present reference set and on the inclusion of additional not yet represented skin tumor entities.

We demonstrate the presence of distinct DNA-methylation patterns in a large series of benign and malignant epithelial, neuroectodermal and mesenchymal cutaneous tumors. A classifier model for tumor type prediction based on DNA methylation data has been developed and will be further optimized by the addition of more datasets in the future.

## Methods

### Tissue samples

A reference set including 1,546 cutaneous and subcutaneous tumors was compiled based on morphological examination by experienced dermatopathologists. All tumors were from individual patients except for two patients contributing two different tumor types each from different localizations. Likewise, the non-overlapping independent and external validation set of 274 tumors also comprised tumors from individual patients. Material was obtained from the archives and tumor banks of different pathology departments and the rare tumors in children (STEP) registry in Tübingen. The rarity of many of the lesions did not allow for a single institution series. All samples were pseudonymized before inclusion in the study. There was no bias for race, age or gender. All samples were included in compliance with local ethical standards. The study was approved by the ethics committee of the Medical Faculty of the University of Heidelberg (approval number S-091/2011). The study was performed in accordance with the Declaration of Helsinki. Written informed consent was obtained from all patients. Each lesion was histologically assessed for tumor cell content with a minimum of 60% required for study inclusion. Punches of 1.5 mm diameter were taken from the formalin-fixed and paraffin-embedded (FFPE) tissue blocks. The cohort of 1,546 tumors included samples from 72 different tumor types. In addition, 17 samples of normal skin and 25 samples from peripheral nucleated blood cells were included for control, resulting in a total number of 1,588 samples in the reference set. Full descriptions matching to the abbreviations of methylation classes and information on case numbers within each methylation class is provided in supplementary table 1. Mesenchymal and hematopoietic lesions do occur in the skin. Therefore, 569 methylation datasets included in the skin tumor reference set were taken from the reference set for the Sarcoma Classifier v13.1.2 ^6^. These included 21 AFH, 38 AFX/PDS, 21 ALMO_P/MPC, 10 ARMS, 48 AS, 23 DF/ATFH, 52 DFSP, 12 DTFM, 10 EHE/EHR, 8 EHK, 40 HS, 32 JXG/AXG, 26 SCC, 18 KS, 32 LCH, 10 LIPO, 8 MFS/UPS, 10 MPNST, 64 NF/NFplex, 28 NFA, 17 OFMT and 41 SWN/MYX_N. Four mesenchymal tumor types had only few cases with skin localization in our tumor series. Upon ensuring for each of these tumor types that the methylation profiles from skin lesions matched those of deeper localizing tumors, non-skin tumors were added to those four tumor types. This amounted to 8 ARMS tumors, 5 DTFM tumors, 40 HS tumors, and 31 LCH tumors.

The independent validation set consisted of 274 tumors from the Dermatology department of the University of Düsseldorf. The tumors of the validation set are specified in supplementary table 3.

### DNA processing and methylation analysis

Genomic DNA was extracted using the Maxwell® 16 FFPE Plus LEV DNA Kit for archived tissue. Extraction was performed with the automated Maxwell device (Promega, Madison, WI, USA) following the manufacturer’s instructions. Usually, 300 ng of DNA was subjected to sodium bisulfite conversion; however, DNA samples with a minimum of 100 ng DNA were also processed. The Illumina Infinium HumanMethylation450 (450k) array, Illumina Infinium MethylationEPIC (EPIC) array and Illumina Infinium MethylationEPICv2 (EPICv2) microarrays were used to obtain genome-wide DNA methylation data for tumor samples and normal control tissues according to the manufacturer’s instructions (Illumina, San Diego, USA). On-chip quality metrics of all samples were carefully controlled.

Data analyses were performed as previously described ^8^. Briefly, R version 4.3.3 was employed for all computational procedures. Raw signal intensities were obtained from IDAT files using the minfi Bioconductor package version 1.58.0 ^27^. Illumina EPIC, EPICv2 and 450k samples were merged into a combined dataset by selecting the intersection of probes present on each of the array formats (combineArrays function in minfi). Each sample was individually normalized with the single-sample normal-exponential out-of-band (NOOB) method, which performs a background correction and a dye-bias correction. Subsequently, a correction for the array type (450k, EPIC and EPICv2) was performed by fitting univariable linear models to the log2-transformed intensity values (removeBatchEffect function in the limma package version 3.30.11). The methylated and unmethylated signals were corrected individually. Beta-values were calculated from the retransformed intensities using an offset of 100 (as recommended by Illumina).

### Methylation Data Quality Control

The “detectionP” is based on detection p-values for all probed genomic positions (https://rdrr.io/bioc/minfi/man/detectionP.html). The detection p-value threshold indicates the probability that the observed signal is due to background noise. A cutoff of p < 0.05 is usually recommended for detection p-values. Only cases with p below this threshold were included.

*Minfi* further provides a quality control metric that uses the log median intensity in both the methylated (M; Median Log2 Meth) and unmethylated (U; Median Log2 Unmeth) channels. When plotting these two medians against each other, good samples tend to cluster together, while failed samples tend to separate and have lower median intensities.

The reference training data set as well as the validation data sets were filtered to contain only samples that exceeded the following three data quality-relevant control metrics: “Fraction of detectionP < 0.05” > 0.95; Median Log2 Meth > 8; Median Log2 Unmeth > 8. Further, all samples of the data set indicating matching genotypes based on the SNPs on the methylation arrays were also de-duplicated to prevent inclusion of the same patient sample more than once.

### Dimensionality reduction

For visualization of the methylation landscape, Uniform Manifold Approximation and Projection (UMAP; R-package uwot v0.2.2) was performed on the top 30,000 most variable CpG probes using weighted Pearson correlation distance. UMAP coordinates were computed for all reference and validation samples jointly (Figure 1).

### Classifier training

Classifier training was performed as described ^3,28^. First, we preselected the 20,000 CpG probes with the highest standard deviation. On these probes, we applied a permutation-based variable importance measure (R-package randomForest v4.7-1.2) to select the 10,000 most informative CpG probes as features for the final Random Forest (RF). Unbalanced class sample sizes were considered by down-sampling each bootstrap sample to the minority class. Next, a ridge-penalized multinomial logistic regression model (R-package glmnet v4.1-8) was fitted to calibrate the RF output, mapping raw prediction scores to probability estimates. An optimal penalization parameter was chosen by a ten-fold cross-validation. Combining classifier outputs with a logistic regression model is an ensemble strategy known as stacking.

### Classifier validation

To evaluate the classifier, a five-fold nested cross-validation scheme generated out-of-sample RF scores that enabled us to fit and validate the calibration models in each fold. The complete probe selection (standard deviation filter and permutation importance) was repeated within each outer training fold, so that the held-out samples did not contribute to the selected probes. To measure the performance of the classifier the following metrics and figures were generated: Accuracy, Balanced Accuracy, F1 (Supplementary Figure 1), multiclass Log Loss, multiclass Brier Score, Calibration Plots (Figure 2), Confusion Matrix (Figure 3). In addition, receiver operating characteristics (ROC) curves and accompanying areas under the curve (AUC) are generated by binarizing multiclass predictions (correct vs. incorrect) (R-package pROC v1.18.5) (Figure 2D, Supplementary Figure 2).

**Figure 3.**
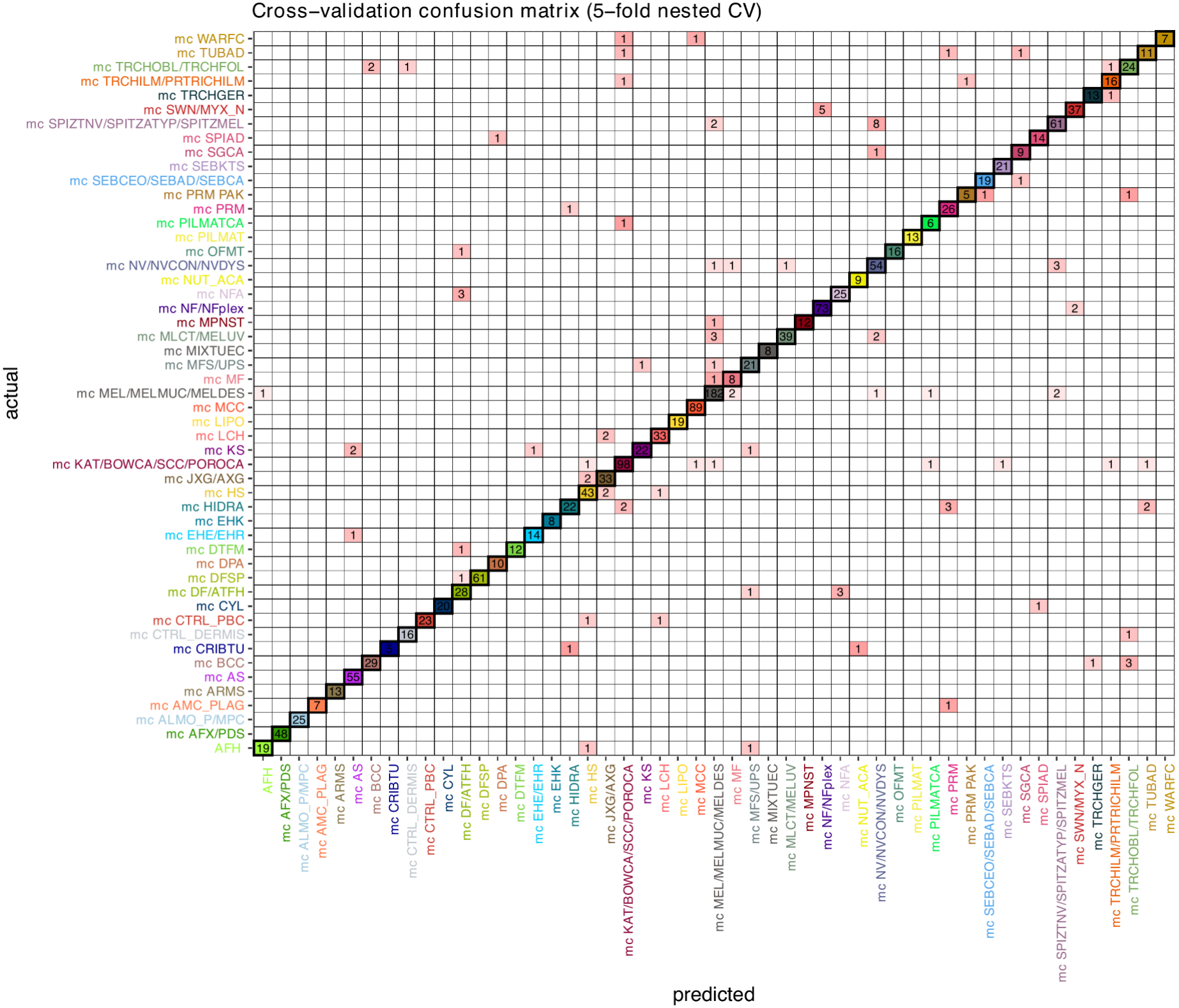
Cross-validation confusion matrix. Five-fold nested cross-validation with the probe selection within each training fold. Diagonal cells are colored by methylation class. Off-diagonal cells indicate misclassifications with red intensity proportional to the error rate relative to class size. Numbers indicate sample counts.

### Estimating tumor cell content from DNA methylation data

Tumor cell content for all reference and validation samples was estimated using a deconvolution approach based on a previously published reference signature matrix developed for immune cell deconvolution in CNS tumors (https://pubmed.ncbi.nlm.nih.gov/32859926/). This matrix (https://github.com/dannlbol/mcibersort_scripts/blob/master/OPT2_0.2_200_SigEdit.txt) was derived from DNA methylation profiles of pure, flow-sorted cell populations, including profiles from cancer cell lines representative of CNS tumors and malignant rhabdoid tumors (MRT). Cell type fractions were inferred by applying this reference matrix with the EpiDISH package using Robust Partial Correlations (RPC).

In addition, for samples analyzed with the HumanMethylation450 (450k) or Illumina Infinium MethylationEPIC (EPIC) array, the R package RF_Purify (https://pmc.ncbi.nlm.nih.gov/articles/PMC6697926/) was used to estimate the tumor cell content (EPICv2 samples cannot be analyzed with RF_Purify). The tumor cell content estimates from both methods were well correlated.

### CNV analysis

Gene-level copy number variations were derived from methylation array data with the R package conumee 2.0 ^29^. Homozygous deletions and amplifications were assessed by visual inspection of the CNV plots. The log2 ratios of all reference samples are given in supplementary table 5.

### Use of large language models

An AI assistant (Claude, Anthropic) was used to help draft and edit parts of the text. The authors checked the text and take full responsibility for the content of the manuscript.

## Data Availability

All data produced in the present study are available upon reasonable request to the authors

## Code availability

The code for the probe selection, the Random Forest training, the score calibration and the nested cross-validation is available at https://github.com/mwsill/skin_cancer_classifier under the MIT license. The Skin Tumor Classifier is accessible at https://epignostix.com.

## Figure legends

**Supplementary Figure 1**. Per-class classifier performance from 5-fold nested cross-validation. (A) Balanced accuracy and (B) F1 score for each of the 51 methylation classes. Bars are colored by class. Sample sizes are indicated in parentheses.

**Supplementary Figure 2**. One-versus-rest receiver operating characteristic curves for each of the 51 methylation classes with corresponding AUC values.

**Supplementary Figure 3**. Sample distribution across the 51 methylation classes in the reference cohort (n=1,588).

**Supplementary Figure 4**. Summary copy number variation (CNV) plots for each methylation class.

**Supplementary Figure 5**. Copy number variation load in Spitz nevus, atypical Spitz tumor and Spitz melanoma (upper panel). CNV plots of three atypical Spitz tumors (left panels) and Spitz melanomas (right panels) exhibiting homozygous deletion of the chromosomal region spanning *CDKN2A/B*.

**Supplementary Figure 6**. Relationship between estimated tumor cell content and classifier prediction in the validation cohort (n=274). (A) Proportion of cases reaching a prediction at the 0.9 score threshold as a function of estimated tumor cell content. (B) Individual calibrated classifier scores versus tumor cell content. Green and red points indicate scores above and below 0.9, respectively.

## Table legends

**Supplementary table 1**. Tumor types and abbreviations of all 1588 samples included in the reference set. Distinct composite methylation groups are shown.

**Supplementary table 2**. Description of the methylation classes

**Supplementary table 3**. Original diagnosis of 274 cases in the validation set and prediction of the v10.1 skin tumor classifier.

**Supplementary table 4**. Copy number variation in samples from the reference set and copy number variation loads for the samples.

**Supplementary table 5**. Gene-level copy number variation in the 1,588 samples of the reference set. The values are log2 ratios for 29 gene loci, derived from the methylation array data. The methylation class and the tumor type of each sample are given.

## Acknowledgements

This work was supported by an Illumina Medical Research Grant. We thank Arno Ruetten (Dermatopathology Friedrichshafen, Friedrichshafen, Germany) for contributing cases.

## Author contributions

FT, FKA, TK, MSi and AvD developed the project. MSi, DSchr, NJ and TL performed the data analysis and dealt with biomathematical and -statistical aspects. FT, PGK, PCWH, KGG, DScha, BG, ZA, PJ, MAH, GJ, UEF, IBB, TM, EP, RA, SF, JH, CV, KDA, MM, MSn, DC and TK contributed cases to the reference set. GR and JR contributed cases to the validation set. FKA, DER, HAH, WH, JKW and AE performed the histological evaluation. All authors critically discussed the results and reviewed the manuscript.

## Competing interests

Andreas von Deimling, Felix Sahm, Stefan Pfister, Matija Snuderl, David Capper, David TW. Jones, Daniel Schrimpf and Martin Sill are founders and shareholders of Heidelberg Epignostix GmbH. Natalie Jäger, Daniel Schrimpf and Martin Sill are full-time employees, and David TW. Jones is a part-time employee of Heidelberg Epignostix GmbH. Stefan Pfister, Andreas von Deimling, David TW. Jones, David Capper and Martin Sill are inventors of the patent EP3268492 (application EP16710700, “DNA-methylation based method for classifying tumor species”; proprietors: Deutsches Krebsforschungszentrum and Ruprecht-Karls-Universität Heidelberg; granted). Martin Sill, Stefan Pfister, David TW. Jones, Andreas von Deimling, David Capper, Felix Sahm and Daniel Schrimpf are inventors of the patent application EP4384959 (application 22856839.0, “Method for classification of cancer”; applicants: Deutsches Krebsforschungszentrum, Universität Heidelberg and the inventors; pending, examination requested). The two patents cover methods for the classification of tumors from DNA methylation data. The remaining authors declare no competing interests.

## Notes

**Funding sources:** This work was supported by an Illumina Medical Research Grant.

**Conflicts of Interest:** Andreas von Deimling, Felix Sahm, Stefan Pfister, Matija Snuderl, David Capper, David TW. Jones, Daniel Schrimpf and Martin Sill are founders and shareholders of Heidelberg Epignostix GmbH. Natalie Jäger, Daniel Schrimpf and Martin Sill are full-time employees, and David TW. Jones is a part-time employee of Heidelberg Epignostix GmbH.Stefan Pfister, Andreas von Deimling, David TW. Jones, David Capper and Martin Sill are inventors of the patent EP3268492 (application EP16710700, “DNA-methylation based method for classifying tumor species”; proprietors: Deutsches Krebsforschungszentrum and Ruprecht-Karls-Universität Heidelberg; granted). Martin Sill, Stefan Pfister, David TW. Jones, Andreas von Deimling, David Capper, Felix Sahm and Daniel Schrimpf are inventors of the patent application EP4384959 (application 22856839.0, “Method for classification of cancer”; applicants: Deutsches Krebsforschungszentrum, Universität Heidelberg and the inventors; pending, examination requested). The two patents cover methods for the classification of tumors from DNA methylation data.

### Author Declarations

The ethics committee of the Medical Faculty of the University of Heidelberg gave ethical approval for this work (approval number S-091/2011). The study was performed in accordance with the Declaration of Helsinki. Written informed consent was obtained from all patients.

