## Supplemental Information for "Advancing skin tumor diagnostics with DNA methylation-based classification"

#### Contents


Supplementary Figure 1

Supplementary Figure 2

Supplementary Figure 3

Supplementary Figure 4

Supplementary Figure 5

Supplementary Figure 6

Titles of Supplementary Tables 1–5 (separate Excel files)

### Supplementary Figure 1.

Per-class classifier performance from 5-fold nested cross-validation. (A) Balanced accuracy and (B) F1 score for each of the 51 methylation classes. Bars are colored by class. Sample sizes are indicated in parentheses.

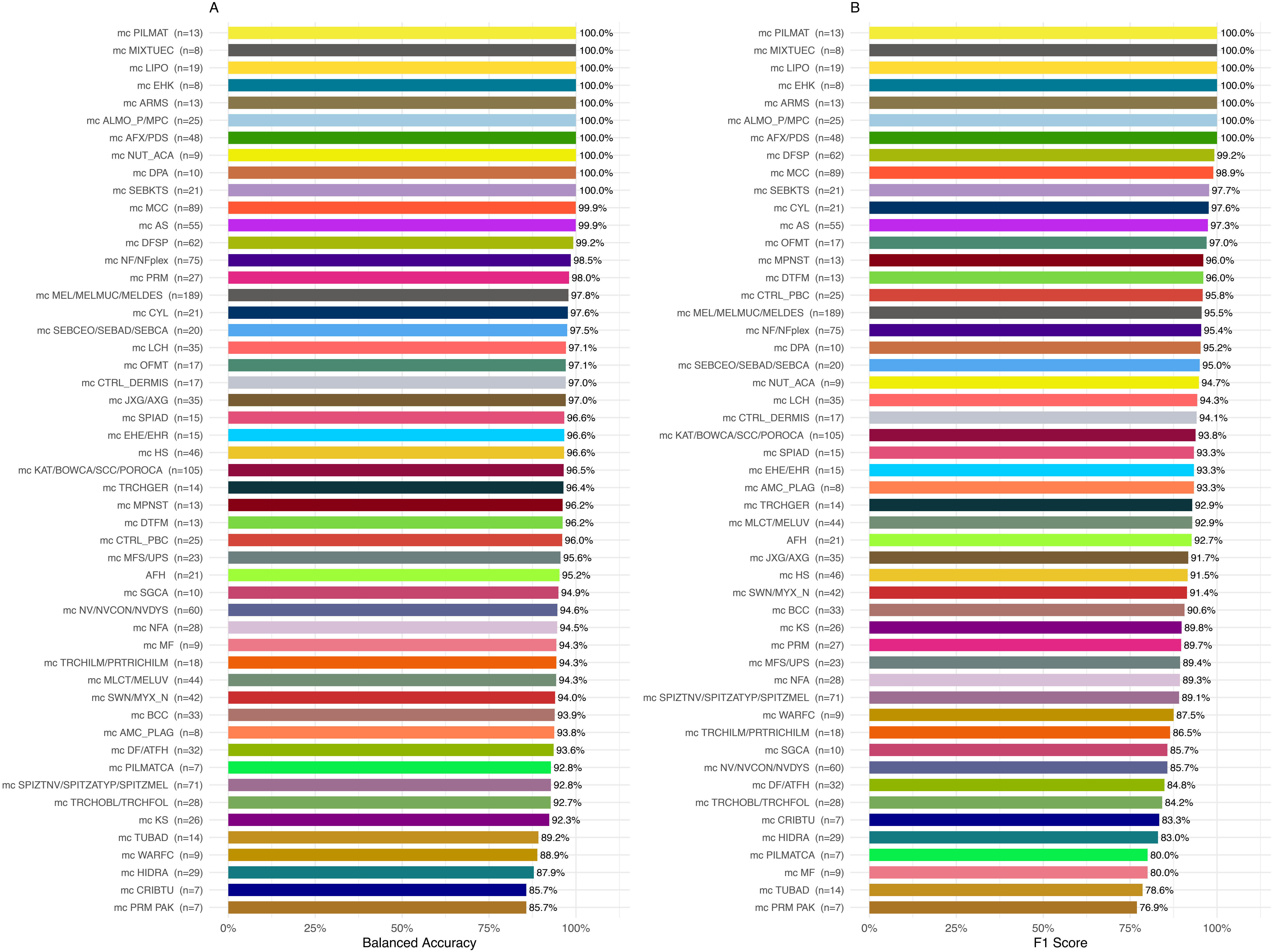

A
mc PILMAT (n=13) 100.0%
mc MIXTUEC (n=8) 100.0%
mc LIPO (n=19) 100.0%
mc EHK (n=8) 100.0%
mc ARMS (n=13) 100.0%
mc ALMO_P/MPC (n=25) 100.0%
mc AFX/PDS (n=48) 100.0%
mc NUT_ACA (n=9) 100.0%
mc DPA (n=10) 100.0%
mc SEBKTS (n=21) 100.0%
mc MCC (n=89) 99.9%
mc AS (n=55) 99.9%
mc DFSP (n=62) 99.2%
mc NF/NFplex (n=75) 98.5%
mc PRM (n=27) 98.0%
mc MEL/MELMUC/MELDES (n=189) 97.8%
mc CYL (n=21) 97.6%
mc SEBCEO/SEBAD/SEBCA (n=20) 97.5%
mc LCH (n=35) 97.1%
mc OFMT (n=17) 97.1%
mc CTRL_DERMIS (n=17) 97.0%
mc JXG/AXG (n=35) 97.0%
mc SPIAD (n=15) 96.6%
mc EHE/EHR (n=15) 96.6%
mc HS (n=46) 96.6%
mc KAT/BOWCA/SCC/POROCA (n=105) 96.5%
mc TRCHGER (n=14) 96.4%
mc MPNST (n=13) 96.2%
mc DTFM (n=13) 96.2%
mc CTRL_PBC (n=25) 96.0%
mc MFS/UPS (n=23) 95.6%
AFH (n=21) 95.2%
mc SGCA (n=10) 94.9%
mc NV/NVCON/NVDYS (n=60) 94.6%
mc NFA (n=28) 94.5%
mc MF (n=9) 94.3%
mc TRCHILM/PRTRICHILM (n=18) 94.3%
mc MLCT/MELUV (n=44) 94.3%
mc SWN/MYX_N (n=42) 94.0%
mc BCC (n=33) 93.9%
mc AMC_PLAG (n=8) 93.8%
mc DF/ATFH (n=32) 93.6%
mc PILMATCA (n=7) 92.8%
mc SPIZTNV/SPITZATYP/SPITZMEL (n=71) 92.8%
mc TRCHOBL/TRCHFOL (n=28) 92.7%
mc KS (n=26) 92.3%
mc TUBAD (n=14) 89.2%
mc WARFC (n=9) 88.9%
mc HIDRA (n=29) 87.9%
mc CRIBTU (n=7) 85.7%
mc PRM PAK (n=7) 85.7%
0% 25% 50% 75% 100%
Balanced Accuracy
B
mc PILMAT (n=13) 100.0%
mc MIXTUEC (n=8) 100.0%
mc LIPO (n=19) 100.0%
mc EHK (n=8) 100.0%
mc ARMS (n=13) 100.0%
mc ALMO_P/MPC (n=25) 100.0%
mc AFX/PDS (n=48) 100.0%
mc DFSP (n=62) 99.2%
mc MCC (n=89) 98.9%
mc SEBKTS (n=21) 97.7%
mc CYL (n=21) 97.6%
mc AS (n=55) 97.3%
mc OFMT (n=17) 97.0%
mc MPNST (n=13) 96.0%
mc DTFM (n=13) 96.0%
mc CTRL_PBC (n=25) 95.8%
mc MEL/MELMUC/MELDES (n=189) 95.5%
mc NF/NFplex (n=75) 95.4%
mc DPA (n=10) 95.2%
mc SEBCEO/SEBAD/SEBCA (n=20) 95.0%
mc NUT_ACA (n=9) 94.7%
mc LCH (n=35) 94.3%
mc CTRL_DERMIS (n=17) 94.1%
mc KAT/BOWCA/SCC/POROCA (n=105) 93.8%
mc SPIAD (n=15) 93.3%
mc EHE/EHR (n=15) 93.3%
mc AMC_PLAG (n=8) 93.3%
mc TRCHGER (n=14) 92.9%
mc MLCT/MELUV (n=44) 92.9%
AFH (n=21) 92.7%
mc JXG/AXG (n=35) 91.7%
mc HS (n=46) 91.5%
mc SWN/MYX_N (n=42) 91.4%
mc BCC (n=33) 90.6%
mc KS (n=26) 89.8%
mc PRM (n=27) 89.7%
mc MFS/UPS (n=23) 89.4%
mc NFA (n=28) 89.3%
mc SPIZTNV/SPITZATYP/SPITZMEL (n=71) 89.1%
mc WARFC (n=9) 87.5%
mc TRCHILM/PRTRICHILM (n=18) 86.5%
mc SGCA (n=10) 85.7%
mc NV/NVCON/NVDYS (n=60) 85.7%
mc DF/ATFH (n=32) 84.8%
mc TRCHOBL/TRCHFOL (n=28) 84.2%
mc CRIBTU (n=7) 83.3%
mc HIDRA (n=29) 83.0%
mc PILMATCA (n=7) 80.0%
mc MF (n=9) 80.0%
mc TUBAD (n=14) 78.6%
mc PRM PAK (n=7) 76.9%
0% 25% 50% 75% 100%
F1 Score

#### Supplementary Figure 2.

One-versus-rest receiver operating characteristic curves for each of the 51 methylation classes with corresponding AUC values.

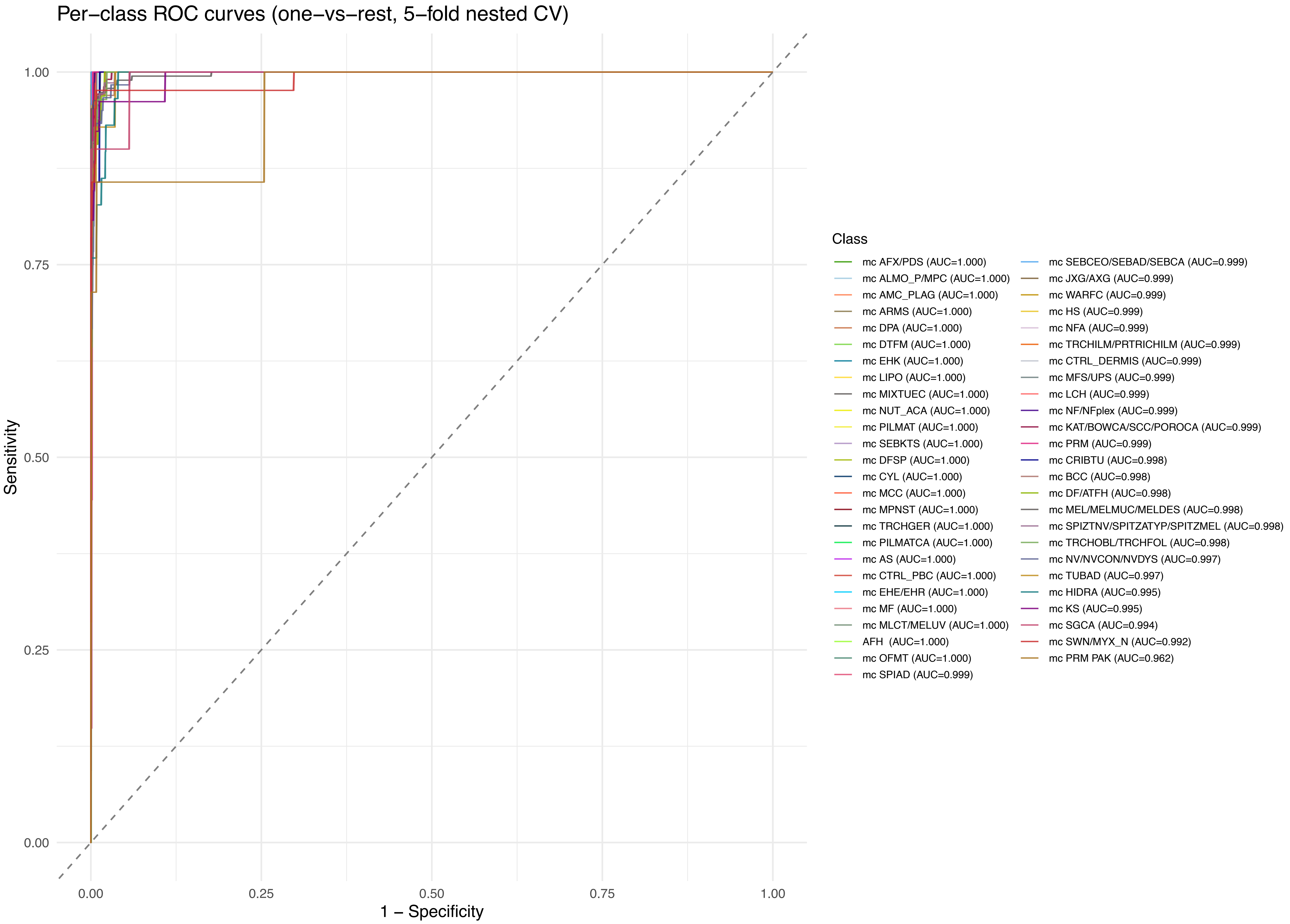

Per−class ROC curves (one−vs−rest, 5−fold nested CV)
Sensitivity
1.00
0.75
0.50
0.25
0.00
0.00
0.25
0.50
0.75
1.00
1 − Specificity
Class
mc AFX/PDS (AUC=1.000)
mc ALMO_P/MPC (AUC=1.000)
mc AMC_PLAG (AUC=1.000)
mc ARMS (AUC=1.000)
mc DPA (AUC=1.000)
mc DTFM (AUC=1.000)
mc EHK (AUC=1.000)
mc LIPO (AUC=1.000)
mc MIXTUEC (AUC=1.000)
mc NUT_ACA (AUC=1.000)
mc PILMAT (AUC=1.000)
mc SEBKTS (AUC=1.000)
mc DFSP (AUC=1.000)
mc CYL (AUC=1.000)
mc MCC (AUC=1.000)
mc MPNST (AUC=1.000)
mc TRCHGER (AUC=1.000)
mc PILMATCA (AUC=1.000)
mc AS (AUC=1.000)
mc CTRL_PBC (AUC=1.000)
mc EHE/EHR (AUC=1.000)
mc MF (AUC=1.000)
mc MLCT/MELUV (AUC=1.000)
AFH  (AUC=1.000)
mc OFMT (AUC=1.000)
mc SPIAD (AUC=0.999)
mc SEBCEO/SEBAD/SEBCA (AUC=0.999)
mc JXG/AXG (AUC=0.999)
mc WARFC (AUC=0.999)
mc HS (AUC=0.999)
mc NFA (AUC=0.999)
mc TRCHILM/PRTRICHILM (AUC=0.999)
mc CTRL_DERMIS (AUC=0.999)
mc MFS/UPS (AUC=0.999)
mc LCH (AUC=0.999)
mc NF/NFplex (AUC=0.999)
mc KAT/BOWCA/SCC/POROCA (AUC=0.999)
mc PRM (AUC=0.999)
mc CRIBTU (AUC=0.998)
mc BCC (AUC=0.998)
mc DF/ATFH (AUC=0.998)
mc MEL/MELMUC/MELDES (AUC=0.998)
mc SPIZTNV/SPITZATYP/SPITZMEL (AUC=0.998)
mc TRCHOBL/TRCHFOL (AUC=0.998)
mc NV/NVCON/NVDYS (AUC=0.997)
mc TUBAD (AUC=0.997)
mc HIDRA (AUC=0.995)
mc KS (AUC=0.995)
mc SGCA (AUC=0.994)
mc SWN/MYX_N (AUC=0.992)
mc PRM PAK (AUC=0.962)

### Supplementary Figure 3.

Sample distribution across the 51 methylation classes in the reference cohort (n=1,588).

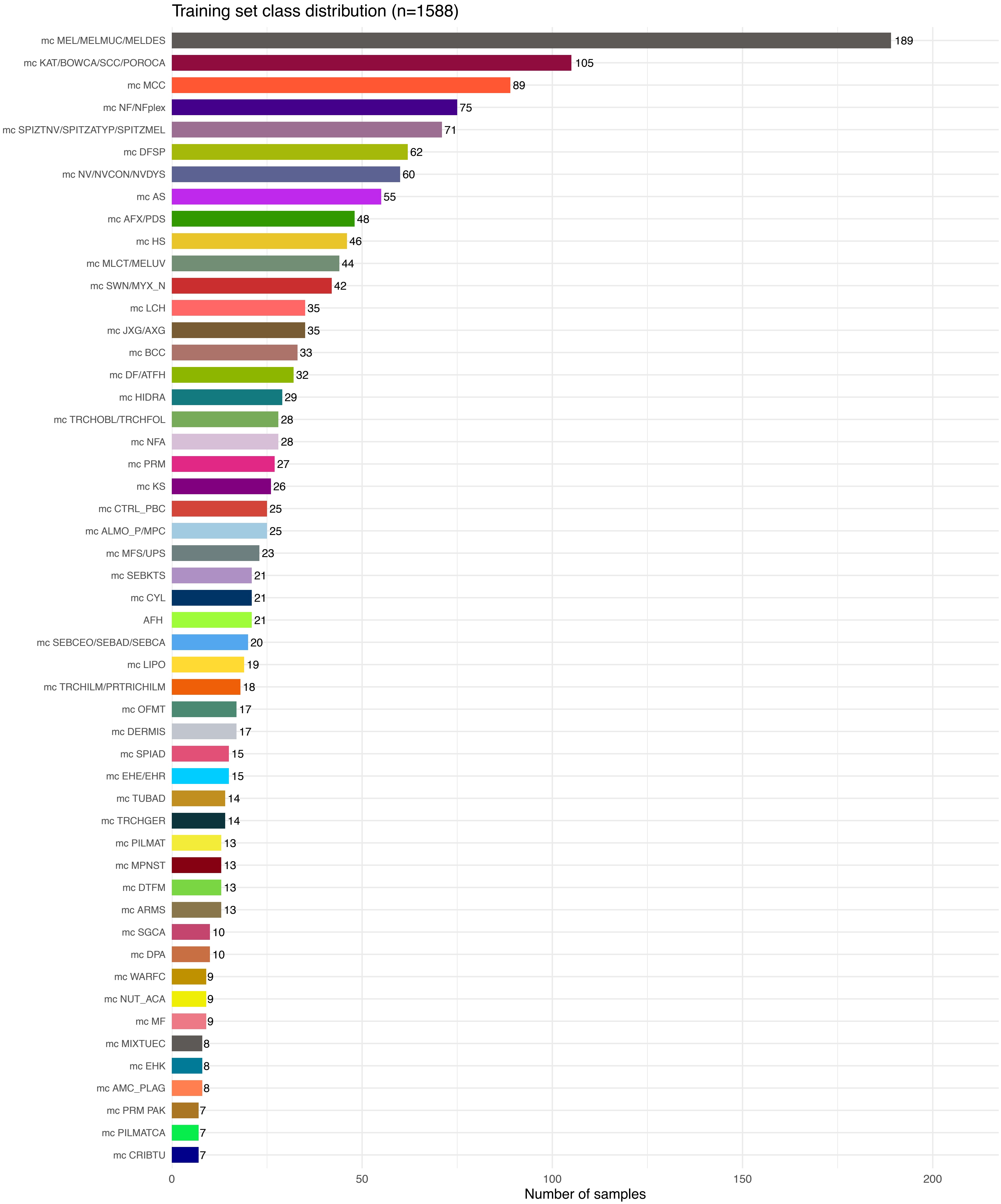

Training set class distribution (n=1588)
mc MEL/MELMUC/MELDES 189
mc KAT/BOWCA/SCC/POROCA 105
mc MCC 89
mc NF/NFplex 75
mc SPIZTNV/SPITZATYP/SPITZMEL 71
mc DFSP 62
mc NV/NVCON/NVDYS 60
mc AS 55
mc AFX/PDS 48
mc HS 46
mc MLCT/MELUV 44
mc SWN/MYX_N 42
mc LCH 35
mc JXG/AXG 35
mc BCC 33
mc DF/ATFH 32
mc HIDRA 29
mc TRCHOBL/TRCHFOL 28
mc NFA 28
mc PRM 27
mc KS 26
mc CTRL_PBC 25
mc ALMO_P/MPC 25
mc MFS/UPS 23
mc SEBKTS 21
mc CYL 21
AFH 21
mc SEBCEO/SEBAD/SEBCA 20
mc LIPO 19
mc TRCHILM/PRTRICHILM 18
mc OFMT 17
mc DERMIS 17
mc SPIAD 15
mc EHE/EHR 15
mc TUBAD 14
mc TRCHGER 14
mc PILMAT 13
mc MPNST 13
mc DTFM 13
mc ARMS 13
mc SGCA 10
mc DPA 10
mc WARFC 9
mc NUT_ACA 9
mc MF 9
mc MIXTUEC 8
mc EHK 8
mc AMC_PLAG 8
mc PRM PAK 7
mc PILMATCA 7
mc CRIBTU 7
0 50 100 150 200
Number of samples

### Supplementary Figure 4.

Summary copy number variation (CNV) plots for each methylation class.

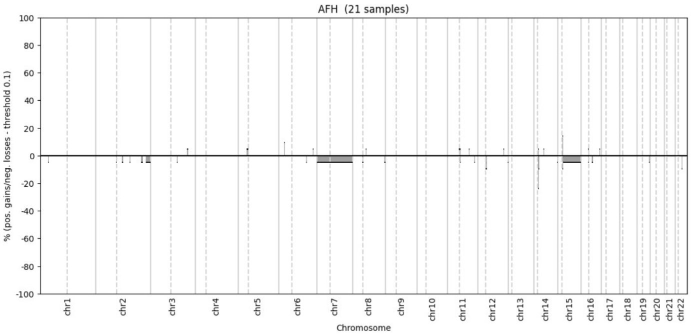

AFH (21 samples)
% (pos. gains/neg. losses - threshold 0.1)
100 80 60 40 20 0 -20 -40 -60 -80 -100
chr1 chr2 chr3 chr4 chr5 chr6 chr7 chr8 chr9 chr10 chr11 chr12 chr13 chr14 chr15 chr16 chr17 chr18 chr19 chr20 chr21 chr22
Chromosome


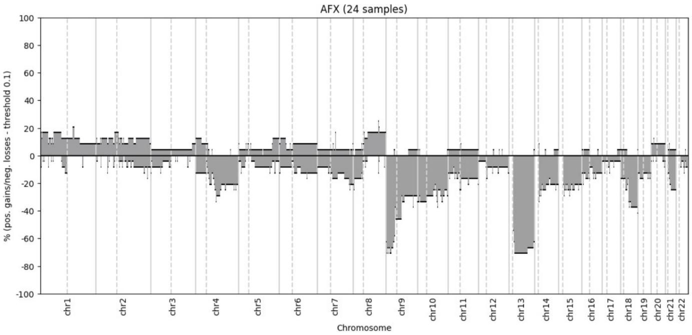

AFX (24 samples)
% (pos. gains/neg. losses - threshold 0.1)
100 80 60 40 20 0 -20 -40 -60 -80 -100
chr1 chr2 chr3 chr4 chr5 chr6 chr7 chr8 chr9 chr10 chr11 chr12 chr13 chr14 chr15 chr16 chr17 chr18 chr19 chr20 chr21 chr22
Chromosome


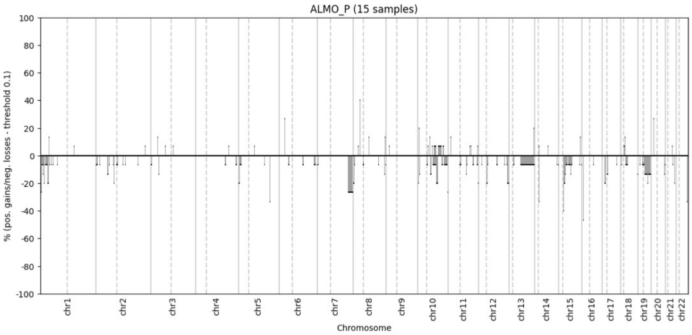

ALMO_P (15 samples)
% (pos. gains/neg. losses - threshold 0.1)
100 80 60 40 20 0 -20 -40 -60 -80 -100
chr1 chr2 chr3 chr4 chr5 chr6 chr7 chr8 chr9 chr10 chr11 chr12 chr13 chr14 chr15 chr16 chr17 chr18 chr19 chr20 chr21 chr22
Chromosome


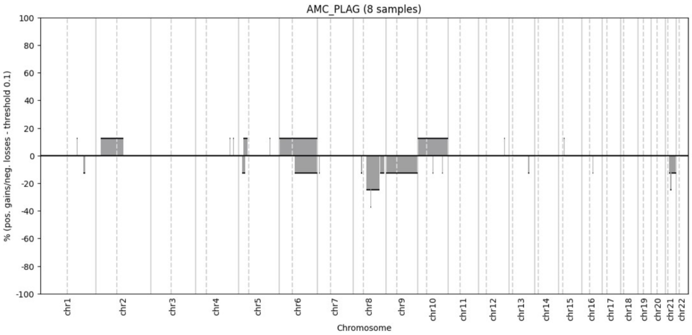

AMC_PLAG (8 samples)
% (pos. gains/neg. losses - threshold 0.1)
100 80 60 40 20 0 -20 -40 -60 -80 -100
chr1 chr2 chr3 chr4 chr5 chr6 chr7 chr8 chr9 chr10 chr11 chr12 chr13 chr14 chr15 chr16 chr17 chr18 chr19 chr20 chr21 chr22
Chromosome


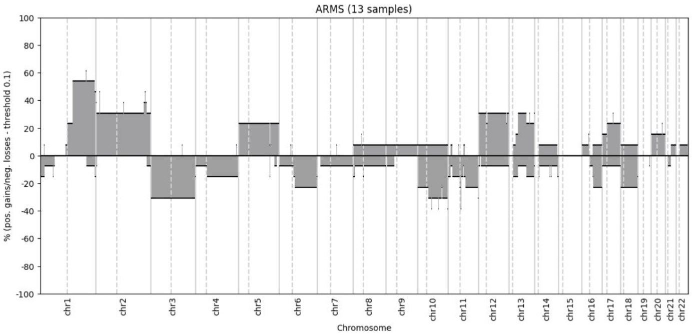

ARMS (13 samples)
% (pos. gains/neg. losses - threshold 0.1)
100 80 60 40 20 0 -20 -40 -60 -80 -100
chr1 chr2 chr3 chr4 chr5 chr6 chr7 chr8 chr9 chr10 chr11 chr12 chr13 chr14 chr15 chr16 chr17 chr18 chr19 chr20 chr21 chr22
Chromosome


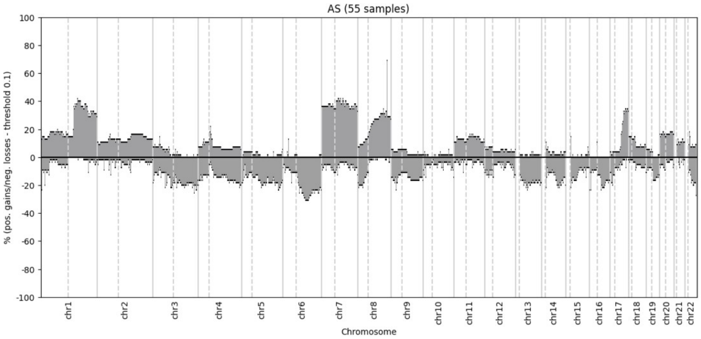

AS (55 samples)
% (pos. gains/neg. losses - threshold 0.1)
100 80 60 40 20 0 -20 -40 -60 -80 -100
chr1 chr2 chr3 chr4 chr5 chr6 chr7 chr8 chr9 chr10 chr11 chr12 chr13 chr14 chr15 chr16 chr17 chr18 chr19 chr20 chr21 chr22
Chromosome


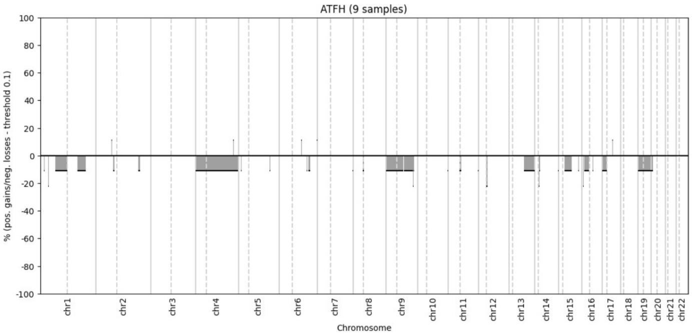

ATFH (9 samples)
% (pos. gains/neg. losses - threshold 0.1)
100 80 60 40 20 0 -20 -40 -60 -80 -100
chr1 chr2 chr3 chr4 chr5 chr6 chr7 chr8 chr9 chr10 chr11 chr12 chr13 chr14 chr15 chr16 chr17 chr18 chr19 chr20 chr21 chr22
Chromosome


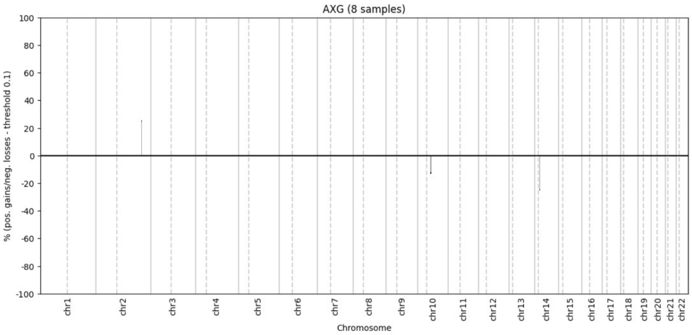

AXG (8 samples)
% (pos. gains/neg. losses - threshold 0.1)
100 80 60 40 20 0 -20 -40 -60 -80 -100
chr1 chr2 chr3 chr4 chr5 chr6 chr7 chr8 chr9 chr10 chr11 chr12 chr13 chr14 chr15 chr16 chr17 chr18 chr19 chr20 chr21 chr22
Chromosome


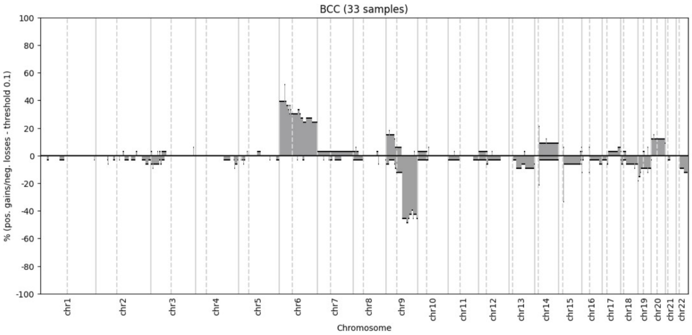

BCC (33 samples)
% (pos. gains/neg. losses - threshold 0.1)
100 80 60 40 20 0 -20 -40 -60 -80 -100
chr1 chr2 chr3 chr4 chr5 chr6 chr7 chr8 chr9 chr10 chr11 chr12 chr13 chr14 chr15 chr16 chr17 chr18 chr19 chr20 chr21 chr22
Chromosome


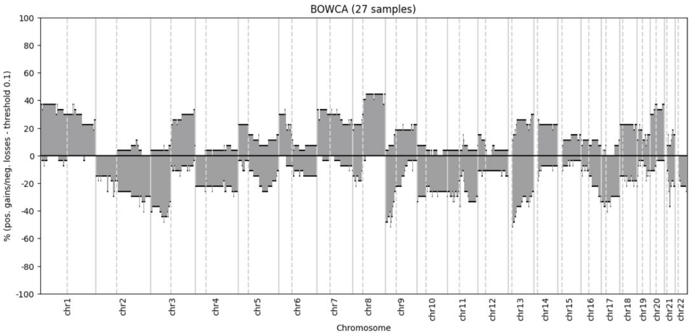

BOWCA (27 samples)
% (pos. gains/neg. losses - threshold 0.1)
100 80 60 40 20 0 -20 -40 -60 -80 -100
chr1 chr2 chr3 chr4 chr5 chr6 chr7 chr8 chr9 chr10 chr11 chr12 chr13 chr14 chr15 chr16 chr17 chr18 chr19 chr20 chr21 chr22
Chromosome

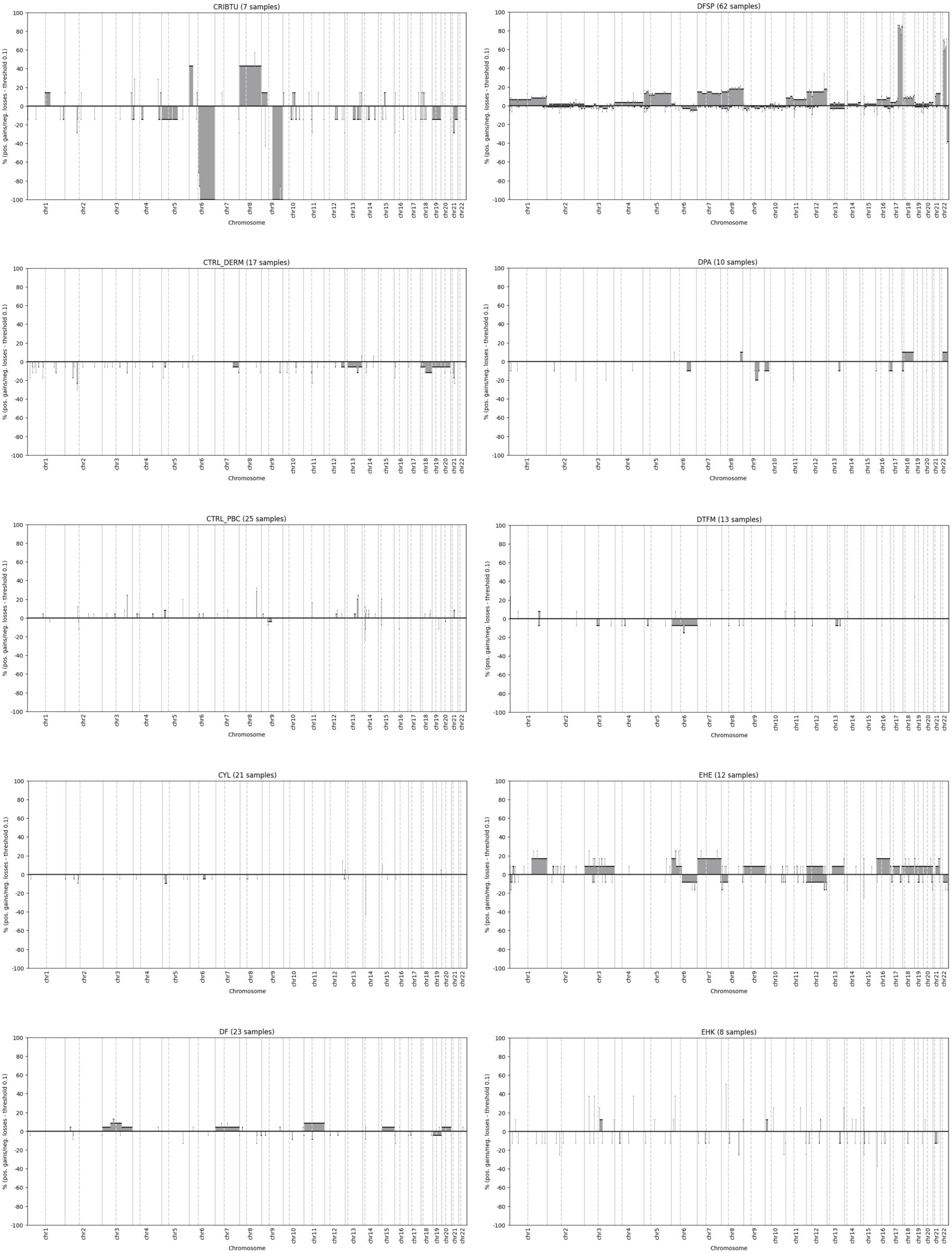

CRIBTU (7 samples)
% (pos. gains/neg. losses - threshold 0.1)
100 80 60 40 20 0 -20 -40 -60 -80 -100
chr1 chr2 chr3 chr4 chr5 chr6 chr7 chr8 chr9 chr10 chr11 chr12 chr13 chr14 chr15 chr16 chr17 chr18 chr19 chr20 chr21 chr22
Chromosome

DFSP (62 samples)
% (pos. gains/neg. losses - threshold 0.1)
100 80 60 40 20 0 -20 -40 -60 -80 -100
chr1 chr2 chr3 chr4 chr5 chr6 chr7 chr8 chr9 chr10 chr11 chr12 chr13 chr14 chr15 chr16 chr17 chr18 chr19 chr20 chr21 chr22
Chromosome

CTRL_DERM (17 samples)
% (pos. gains/neg. losses - threshold 0.1)
100 80 60 40 20 0 -20 -40 -60 -80 -100
chr1 chr2 chr3 chr4 chr5 chr6 chr7 chr8 chr9 chr10 chr11 chr12 chr13 chr14 chr15 chr16 chr17 chr18 chr19 chr20 chr21 chr22
Chromosome

DPA (10 samples)
% (pos. gains/neg. losses - threshold 0.1)
100 80 60 40 20 0 -20 -40 -60 -80 -100
chr1 chr2 chr3 chr4 chr5 chr6 chr7 chr8 chr9 chr10 chr11 chr12 chr13 chr14 chr15 chr16 chr17 chr18 chr19 chr20 chr21 chr22
Chromosome

CTRL_PBC (25 samples)
% (pos. gains/neg. losses - threshold 0.1)
100 80 60 40 20 0 -20 -40 -60 -80 -100
chr1 chr2 chr3 chr4 chr5 chr6 chr7 chr8 chr9 chr10 chr11 chr12 chr13 chr14 chr15 chr16 chr17 chr18 chr19 chr20 chr21 chr22
Chromosome

DTFM (13 samples)
% (pos. gains/neg. losses - threshold 0.1)
100 80 60 40 20 0 -20 -40 -60 -80 -100
chr1 chr2 chr3 chr4 chr5 chr6 chr7 chr8 chr9 chr10 chr11 chr12 chr13 chr14 chr15 chr16 chr17 chr18 chr19 chr20 chr21 chr22
Chromosome

CYL (21 samples)
% (pos. gains/neg. losses - threshold 0.1)
100 80 60 40 20 0 -20 -40 -60 -80 -100
chr1 chr2 chr3 chr4 chr5 chr6 chr7 chr8 chr9 chr10 chr11 chr12 chr13 chr14 chr15 chr16 chr17 chr18 chr19 chr20 chr21 chr22
Chromosome

EHE (12 samples)
% (pos. gains/neg. losses - threshold 0.1)
100 80 60 40 20 0 -20 -40 -60 -80 -100
chr1 chr2 chr3 chr4 chr5 chr6 chr7 chr8 chr9 chr10 chr11 chr12 chr13 chr14 chr15 chr16 chr17 chr18 chr19 chr20 chr21 chr22
Chromosome

DF (23 samples)
% (pos. gains/neg. losses - threshold 0.1)
100 80 60 40 20 0 -20 -40 -60 -80 -100
chr1 chr2 chr3 chr4 chr5 chr6 chr7 chr8 chr9 chr10 chr11 chr12 chr13 chr14 chr15 chr16 chr17 chr18 chr19 chr20 chr21 chr22
Chromosome

EHK (8 samples)
% (pos. gains/neg. losses - threshold 0.1)
100 80 60 40 20 0 -20 -40 -60 -80 -100
chr1 chr2 chr3 chr4 chr5 chr6 chr7 chr8 chr9 chr10 chr11 chr12 chr13 chr14 chr15 chr16 chr17 chr18 chr19 chr20 chr21 chr22
Chromosome

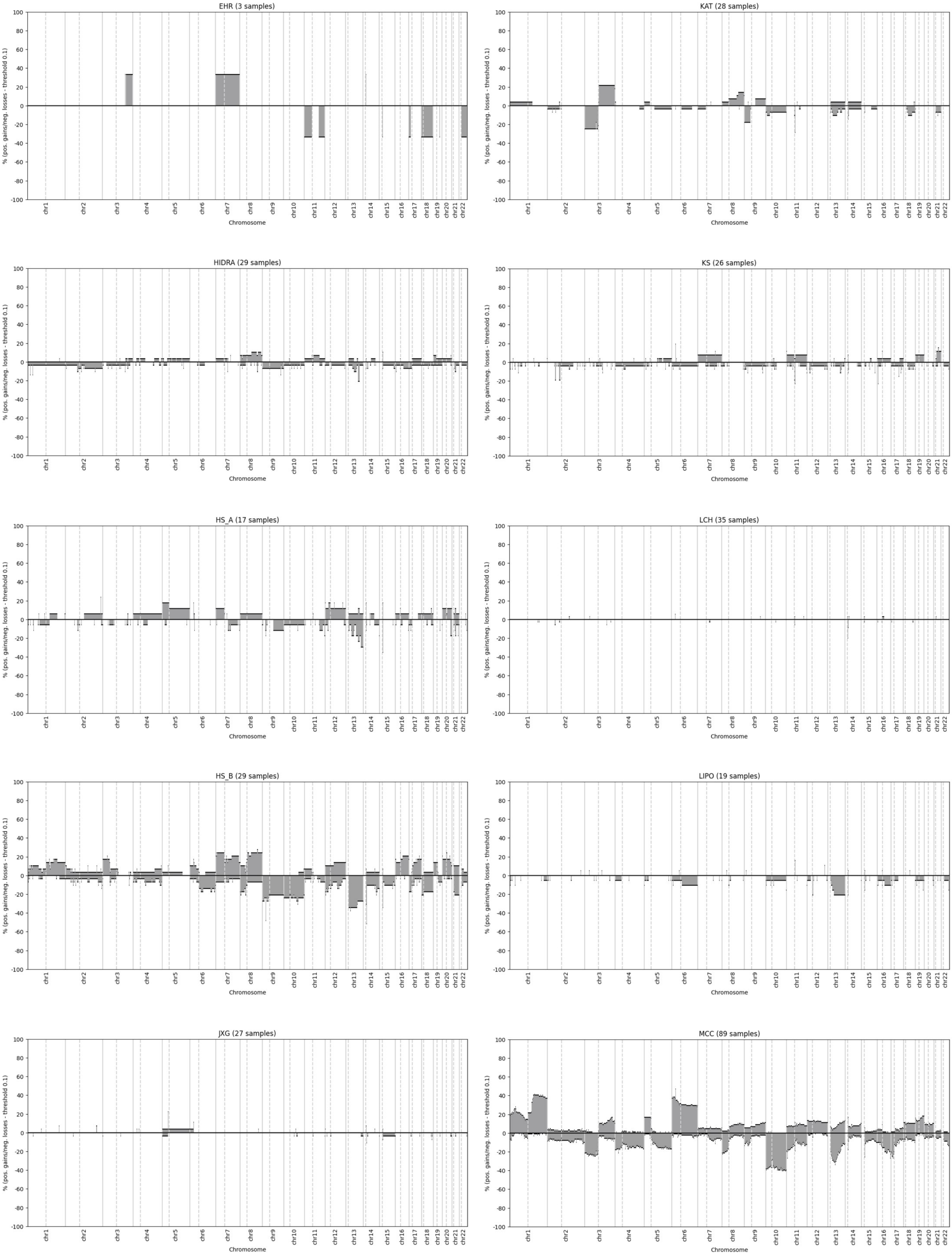

EHR (3 samples)
% (pos. gains/neg. losses - threshold 0.1)
100 80 60 40 20 0 -20 -40 -60 -80 -100
chr1 chr2 chr3 chr4 chr5 chr6 chr7 chr8 chr9 chr10 chr11 chr12 chr13 chr14 chr15 chr16 chr17 chr18 chr19 chr20 chr21 chr22
Chromosome

KAT (28 samples)
% (pos. gains/neg. losses - threshold 0.1)
100 80 60 40 20 0 -20 -40 -60 -80 -100
chr1 chr2 chr3 chr4 chr5 chr6 chr7 chr8 chr9 chr10 chr11 chr12 chr13 chr14 chr15 chr16 chr17 chr18 chr19 chr20 chr21 chr22
Chromosome

HIDRA (29 samples)
% (pos. gains/neg. losses - threshold 0.1)
100 80 60 40 20 0 -20 -40 -60 -80 -100
chr1 chr2 chr3 chr4 chr5 chr6 chr7 chr8 chr9 chr10 chr11 chr12 chr13 chr14 chr15 chr16 chr17 chr18 chr19 chr20 chr21 chr22
Chromosome

KS (26 samples)
% (pos. gains/neg. losses - threshold 0.1)
100 80 60 40 20 0 -20 -40 -60 -80 -100
chr1 chr2 chr3 chr4 chr5 chr6 chr7 chr8 chr9 chr10 chr11 chr12 chr13 chr14 chr15 chr16 chr17 chr18 chr19 chr20 chr21 chr22
Chromosome

HS_A (17 samples)
% (pos. gains/neg. losses - threshold 0.1)
100 80 60 40 20 0 -20 -40 -60 -80 -100
chr1 chr2 chr3 chr4 chr5 chr6 chr7 chr8 chr9 chr10 chr11 chr12 chr13 chr14 chr15 chr16 chr17 chr18 chr19 chr20 chr21 chr22
Chromosome

LCH (35 samples)
% (pos. gains/neg. losses - threshold 0.1)
100 80 60 40 20 0 -20 -40 -60 -80 -100
chr1 chr2 chr3 chr4 chr5 chr6 chr7 chr8 chr9 chr10 chr11 chr12 chr13 chr14 chr15 chr16 chr17 chr18 chr19 chr20 chr21 chr22
Chromosome

HS_B (29 samples)
% (pos. gains/neg. losses - threshold 0.1)
100 80 60 40 20 0 -20 -40 -60 -80 -100
chr1 chr2 chr3 chr4 chr5 chr6 chr7 chr8 chr9 chr10 chr11 chr12 chr13 chr14 chr15 chr16 chr17 chr18 chr19 chr20 chr21 chr22
Chromosome

LIPO (19 samples)
% (pos. gains/neg. losses - threshold 0.1)
100 80 60 40 20 0 -20 -40 -60 -80 -100
chr1 chr2 chr3 chr4 chr5 chr6 chr7 chr8 chr9 chr10 chr11 chr12 chr13 chr14 chr15 chr16 chr17 chr18 chr19 chr20 chr21 chr22
Chromosome

JXG (27 samples)
% (pos. gains/neg. losses - threshold 0.1)
100 80 60 40 20 0 -20 -40 -60 -80 -100
chr1 chr2 chr3 chr4 chr5 chr6 chr7 chr8 chr9 chr10 chr11 chr12 chr13 chr14 chr15 chr16 chr17 chr18 chr19 chr20 chr21 chr22
Chromosome

MCC (89 samples)
% (pos. gains/neg. losses - threshold 0.1)
100 80 60 40 20 0 -20 -40 -60 -80 -100
chr1 chr2 chr3 chr4 chr5 chr6 chr7 chr8 chr9 chr10 chr11 chr12 chr13 chr14 chr15 chr16 chr17 chr18 chr19 chr20 chr21 chr22
Chromosome

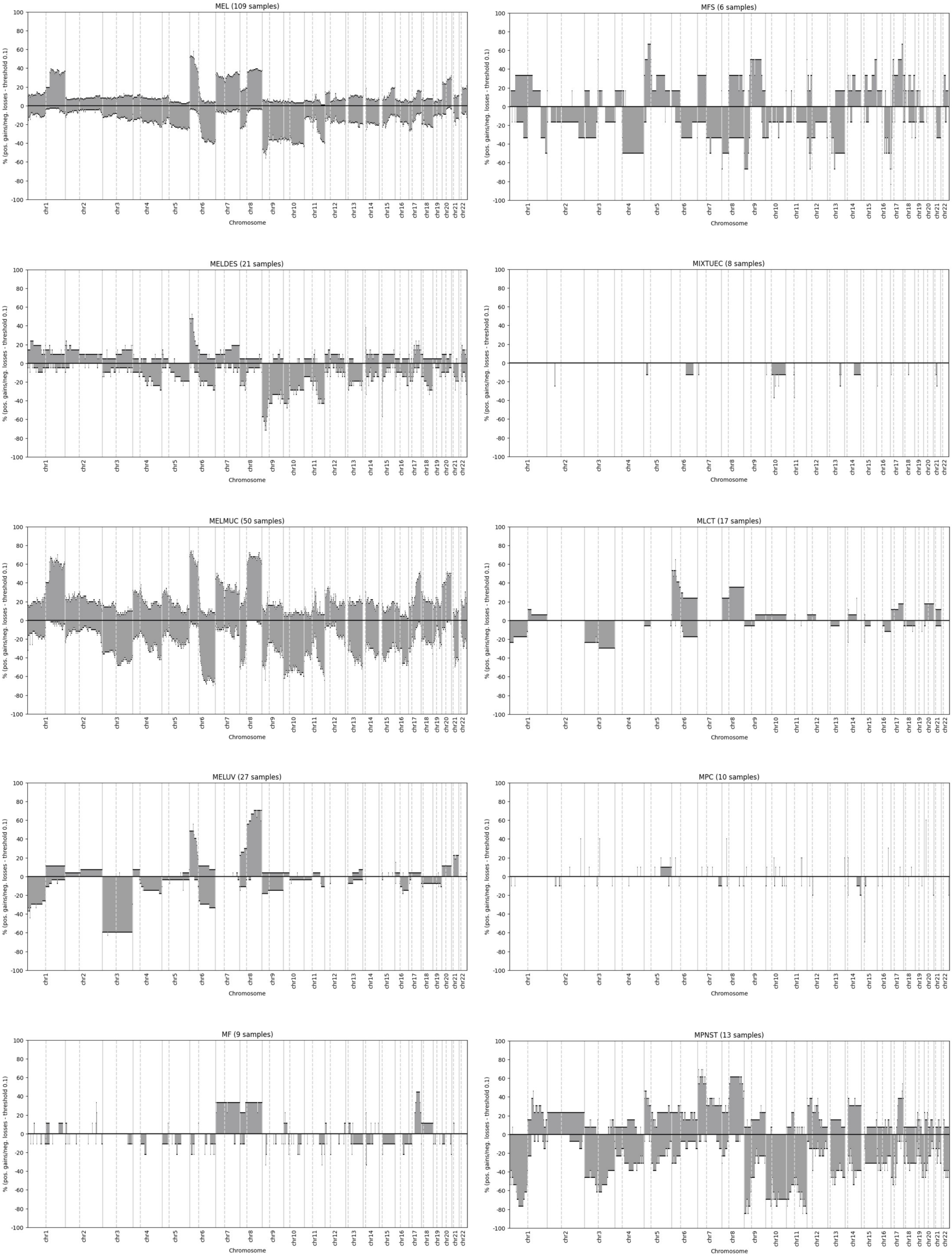

MEL (109 samples)
% (pos. gains/neg. losses - threshold 0.1)
100 80 60 40 20 0 -20 -40 -60 -80 -100
chr1 chr2 chr3 chr4 chr5 chr6 chr7 chr8 chr9 chr10 chr11 chr12 chr13 chr14 chr15 chr16 chr17 chr18 chr19 chr20 chr21 chr22
Chromosome
MFS (6 samples)
% (pos. gains/neg. losses - threshold 0.1)
100 80 60 40 20 0 -20 -40 -60 -80 -100
chr1 chr2 chr3 chr4 chr5 chr6 chr7 chr8 chr9 chr10 chr11 chr12 chr13 chr14 chr15 chr16 chr17 chr18 chr19 chr20 chr21 chr22
Chromosome
MELDES (21 samples)
% (pos. gains/neg. losses - threshold 0.1)
100 80 60 40 20 0 -20 -40 -60 -80 -100
chr1 chr2 chr3 chr4 chr5 chr6 chr7 chr8 chr9 chr10 chr11 chr12 chr13 chr14 chr15 chr16 chr17 chr18 chr19 chr20 chr21 chr22
Chromosome
MIXTUEC (8 samples)
% (pos. gains/neg. losses - threshold 0.1)
100 80 60 40 20 0 -20 -40 -60 -80 -100
chr1 chr2 chr3 chr4 chr5 chr6 chr7 chr8 chr9 chr10 chr11 chr12 chr13 chr14 chr15 chr16 chr17 chr18 chr19 chr20 chr21 chr22
Chromosome
MELMUC (50 samples)
% (pos. gains/neg. losses - threshold 0.1)
100 80 60 40 20 0 -20 -40 -60 -80 -100
chr1 chr2 chr3 chr4 chr5 chr6 chr7 chr8 chr9 chr10 chr11 chr12 chr13 chr14 chr15 chr16 chr17 chr18 chr19 chr20 chr21 chr22
Chromosome
MLCT (17 samples)
% (pos. gains/neg. losses - threshold 0.1)
100 80 60 40 20 0 -20 -40 -60 -80 -100
chr1 chr2 chr3 chr4 chr5 chr6 chr7 chr8 chr9 chr10 chr11 chr12 chr13 chr14 chr15 chr16 chr17 chr18 chr19 chr20 chr21 chr22
Chromosome
MELUV (27 samples)
% (pos. gains/neg. losses - threshold 0.1)
100 80 60 40 20 0 -20 -40 -60 -80 -100
chr1 chr2 chr3 chr4 chr5 chr6 chr7 chr8 chr9 chr10 chr11 chr12 chr13 chr14 chr15 chr16 chr17 chr18 chr19 chr20 chr21 chr22
Chromosome
MPC (10 samples)
% (pos. gains/neg. losses - threshold 0.1)
100 80 60 40 20 0 -20 -40 -60 -80 -100
chr1 chr2 chr3 chr4 chr5 chr6 chr7 chr8 chr9 chr10 chr11 chr12 chr13 chr14 chr15 chr16 chr17 chr18 chr19 chr20 chr21 chr22
Chromosome
MF (9 samples)
% (pos. gains/neg. losses - threshold 0.1)
100 80 60 40 20 0 -20 -40 -60 -80 -100
chr1 chr2 chr3 chr4 chr5 chr6 chr7 chr8 chr9 chr10 chr11 chr12 chr13 chr14 chr15 chr16 chr17 chr18 chr19 chr20 chr21 chr22
Chromosome
MPNST (13 samples)
% (pos. gains/neg. losses - threshold 0.1)
100 80 60 40 20 0 -20 -40 -60 -80 -100
chr1 chr2 chr3 chr4 chr5 chr6 chr7 chr8 chr9 chr10 chr11 chr12 chr13 chr14 chr15 chr16 chr17 chr18 chr19 chr20 chr21 chr22
Chromosome

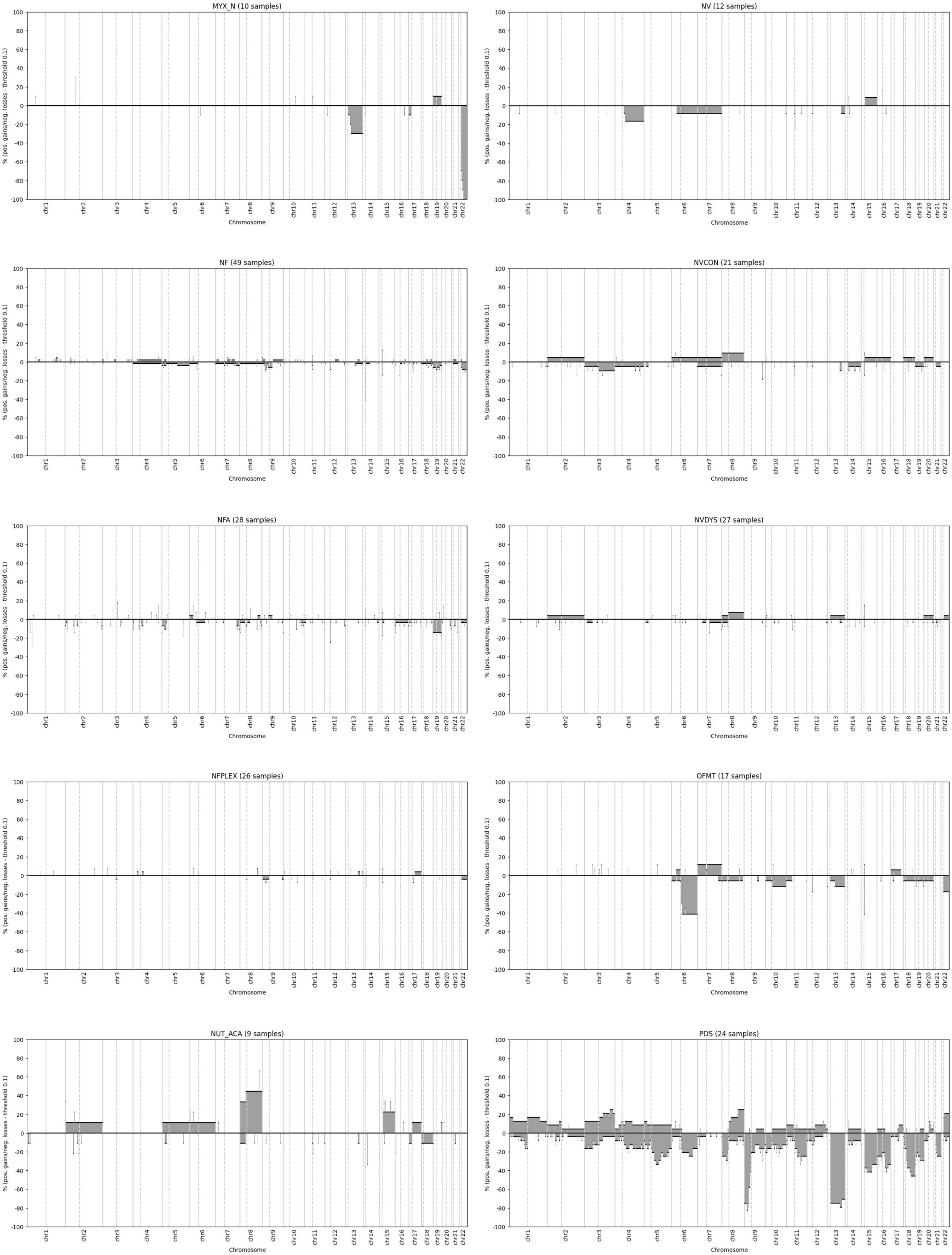

MYX_N (10 samples)
% (pos. gains/neg. losses - threshold 0.1)
100 80 60 40 20 0 -20 -40 -60 -80 -100
chr1 chr2 chr3 chr4 chr5 chr6 chr7 chr8 chr9 chr10 chr11 chr12 chr13 chr14 chr15 chr16 chr17 chr18 chr19 chr20 chr21 chr22
Chromosome

NV (12 samples)
% (pos. gains/neg. losses - threshold 0.1)
100 80 60 40 20 0 -20 -40 -60 -80 -100
chr1 chr2 chr3 chr4 chr5 chr6 chr7 chr8 chr9 chr10 chr11 chr12 chr13 chr14 chr15 chr16 chr17 chr18 chr19 chr20 chr21 chr22
Chromosome

NF (49 samples)
% (pos. gains/neg. losses - threshold 0.1)
100 80 60 40 20 0 -20 -40 -60 -80 -100
chr1 chr2 chr3 chr4 chr5 chr6 chr7 chr8 chr9 chr10 chr11 chr12 chr13 chr14 chr15 chr16 chr17 chr18 chr19 chr20 chr21 chr22
Chromosome

NVCON (21 samples)
% (pos. gains/neg. losses - threshold 0.1)
100 80 60 40 20 0 -20 -40 -60 -80 -100
chr1 chr2 chr3 chr4 chr5 chr6 chr7 chr8 chr9 chr10 chr11 chr12 chr13 chr14 chr15 chr16 chr17 chr18 chr19 chr20 chr21 chr22
Chromosome

NFA (28 samples)
% (pos. gains/neg. losses - threshold 0.1)
100 80 60 40 20 0 -20 -40 -60 -80 -100
chr1 chr2 chr3 chr4 chr5 chr6 chr7 chr8 chr9 chr10 chr11 chr12 chr13 chr14 chr15 chr16 chr17 chr18 chr19 chr20 chr21 chr22
Chromosome

NVDYS (27 samples)
% (pos. gains/neg. losses - threshold 0.1)
100 80 60 40 20 0 -20 -40 -60 -80 -100
chr1 chr2 chr3 chr4 chr5 chr6 chr7 chr8 chr9 chr10 chr11 chr12 chr13 chr14 chr15 chr16 chr17 chr18 chr19 chr20 chr21 chr22
Chromosome

NFPLEX (26 samples)
% (pos. gains/neg. losses - threshold 0.1)
100 80 60 40 20 0 -20 -40 -60 -80 -100
chr1 chr2 chr3 chr4 chr5 chr6 chr7 chr8 chr9 chr10 chr11 chr12 chr13 chr14 chr15 chr16 chr17 chr18 chr19 chr20 chr21 chr22
Chromosome

OFMT (17 samples)
% (pos. gains/neg. losses - threshold 0.1)
100 80 60 40 20 0 -20 -40 -60 -80 -100
chr1 chr2 chr3 chr4 chr5 chr6 chr7 chr8 chr9 chr10 chr11 chr12 chr13 chr14 chr15 chr16 chr17 chr18 chr19 chr20 chr21 chr22
Chromosome

NUT_ACA (9 samples)
% (pos. gains/neg. losses - threshold 0.1)
100 80 60 40 20 0 -20 -40 -60 -80 -100
chr1 chr2 chr3 chr4 chr5 chr6 chr7 chr8 chr9 chr10 chr11 chr12 chr13 chr14 chr15 chr16 chr17 chr18 chr19 chr20 chr21 chr22
Chromosome

PDS (24 samples)
% (pos. gains/neg. losses - threshold 0.1)
100 80 60 40 20 0 -20 -40 -60 -80 -100
chr1 chr2 chr3 chr4 chr5 chr6 chr7 chr8 chr9 chr10 chr11 chr12 chr13 chr14 chr15 chr16 chr17 chr18 chr19 chr20 chr21 chr22
Chromosome

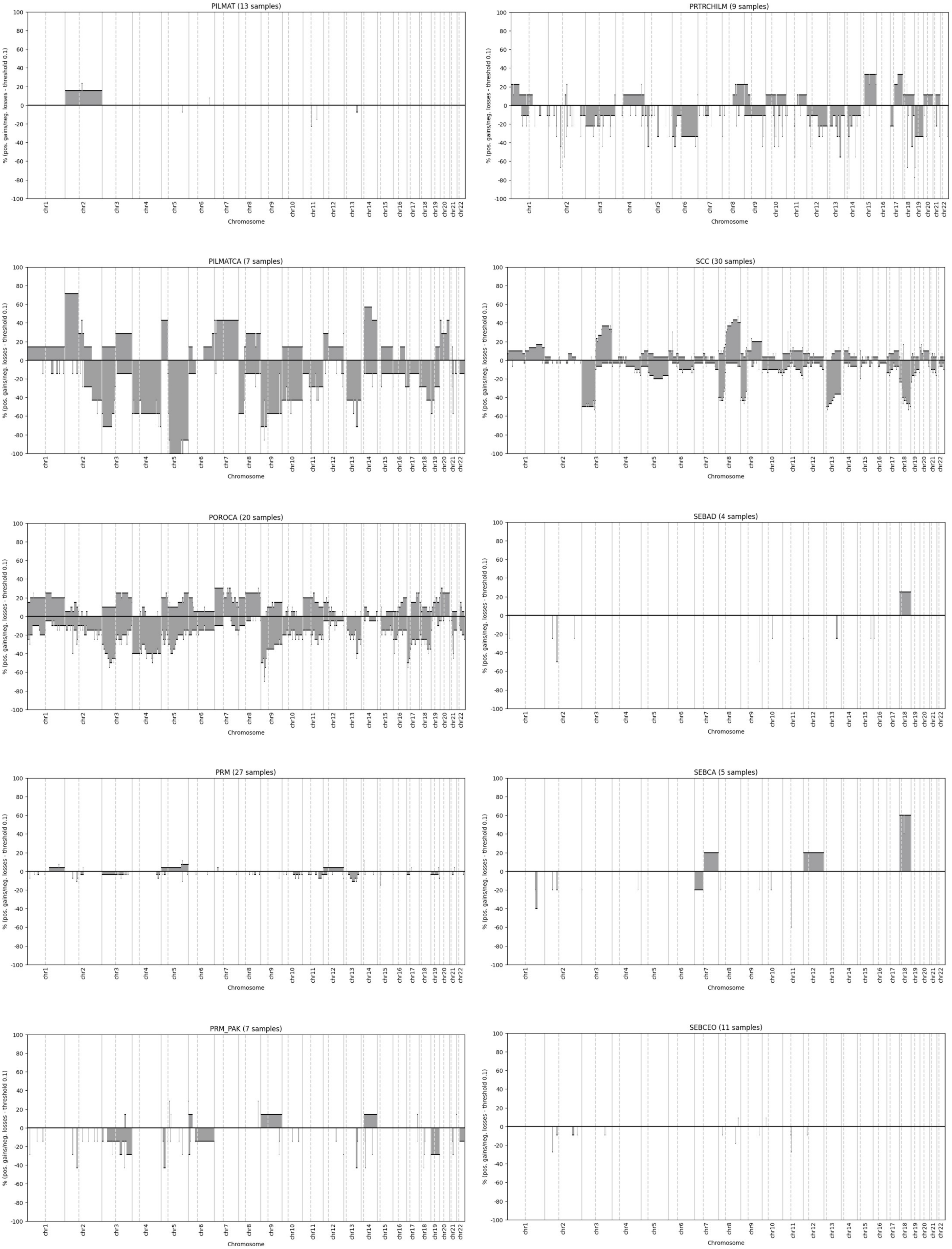

PILMAT (13 samples)
% (pos. gains/neg. losses - threshold 0.1)
100 80 60 40 20 0 -20 -40 -60 -80 -100
chr1 chr2 chr3 chr4 chr5 chr6 chr7 chr8 chr9 chr10 chr11 chr12 chr13 chr14 chr15 chr16 chr17 chr18 chr19 chr20 chr21 chr22
Chromosome

PILMATCA (7 samples)
% (pos. gains/neg. losses - threshold 0.1)
100 80 60 40 20 0 -20 -40 -60 -80 -100
chr1 chr2 chr3 chr4 chr5 chr6 chr7 chr8 chr9 chr10 chr11 chr12 chr13 chr14 chr15 chr16 chr17 chr18 chr19 chr20 chr21 chr22
Chromosome

POROCA (20 samples)
% (pos. gains/neg. losses - threshold 0.1)
100 80 60 40 20 0 -20 -40 -60 -80 -100
chr1 chr2 chr3 chr4 chr5 chr6 chr7 chr8 chr9 chr10 chr11 chr12 chr13 chr14 chr15 chr16 chr17 chr18 chr19 chr20 chr21 chr22
Chromosome

PRM (27 samples)
% (pos. gains/neg. losses - threshold 0.1)
100 80 60 40 20 0 -20 -40 -60 -80 -100
chr1 chr2 chr3 chr4 chr5 chr6 chr7 chr8 chr9 chr10 chr11 chr12 chr13 chr14 chr15 chr16 chr17 chr18 chr19 chr20 chr21 chr22
Chromosome

PRM_PAK (7 samples)
% (pos. gains/neg. losses - threshold 0.1)
100 80 60 40 20 0 -20 -40 -60 -80 -100
chr1 chr2 chr3 chr4 chr5 chr6 chr7 chr8 chr9 chr10 chr11 chr12 chr13 chr14 chr15 chr16 chr17 chr18 chr19 chr20 chr21 chr22
Chromosome

PRTRCHILM (9 samples)
% (pos. gains/neg. losses - threshold 0.1)
100 80 60 40 20 0 -20 -40 -60 -80 -100
chr1 chr2 chr3 chr4 chr5 chr6 chr7 chr8 chr9 chr10 chr11 chr12 chr13 chr14 chr15 chr16 chr17 chr18 chr19 chr20 chr21 chr22
Chromosome

SCC (30 samples)
% (pos. gains/neg. losses - threshold 0.1)
100 80 60 40 20 0 -20 -40 -60 -80 -100
chr1 chr2 chr3 chr4 chr5 chr6 chr7 chr8 chr9 chr10 chr11 chr12 chr13 chr14 chr15 chr16 chr17 chr18 chr19 chr20 chr21 chr22
Chromosome

SEBAD (4 samples)
% (pos. gains/neg. losses - threshold 0.1)
100 80 60 40 20 0 -20 -40 -60 -80 -100
chr1 chr2 chr3 chr4 chr5 chr6 chr7 chr8 chr9 chr10 chr11 chr12 chr13 chr14 chr15 chr16 chr17 chr18 chr19 chr20 chr21 chr22
Chromosome

SEBCA (5 samples)
% (pos. gains/neg. losses - threshold 0.1)
100 80 60 40 20 0 -20 -40 -60 -80 -100
chr1 chr2 chr3 chr4 chr5 chr6 chr7 chr8 chr9 chr10 chr11 chr12 chr13 chr14 chr15 chr16 chr17 chr18 chr19 chr20 chr21 chr22
Chromosome

SEBCEO (11 samples)
% (pos. gains/neg. losses - threshold 0.1)
100 80 60 40 20 0 -20 -40 -60 -80 -100
chr1 chr2 chr3 chr4 chr5 chr6 chr7 chr8 chr9 chr10 chr11 chr12 chr13 chr14 chr15 chr16 chr17 chr18 chr19 chr20 chr21 chr22
Chromosome

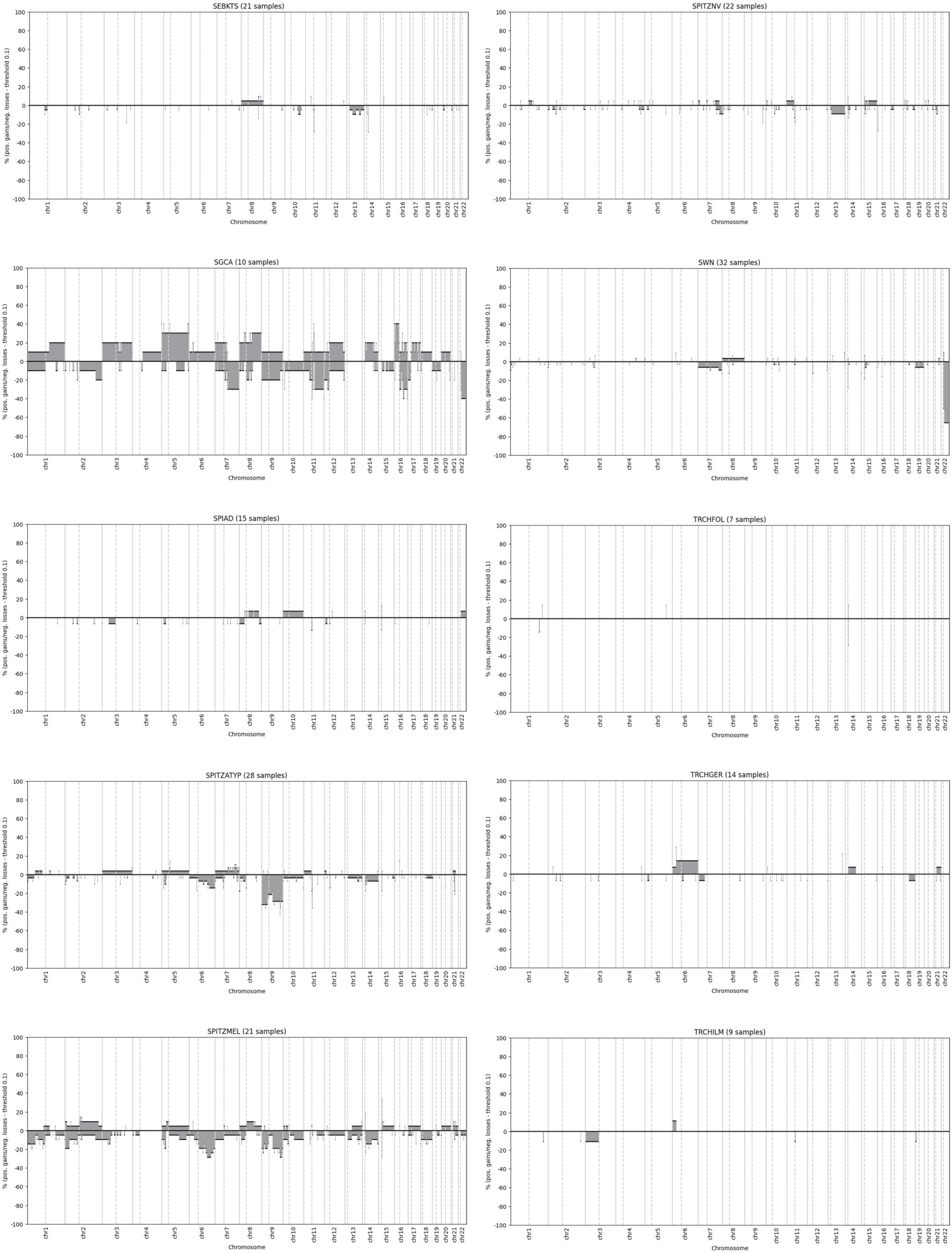

SEBKTS (21 samples)
% (pos. gains/neg. losses - threshold 0.1)
100 80 60 40 20 0 -20 -40 -60 -80 -100
chr1 chr2 chr3 chr4 chr5 chr6 chr7 chr8 chr9 chr10 chr11 chr12 chr13 chr14 chr15 chr16 chr17 chr18 chr19 chr20 chr21 chr22
Chromosome

SGCA (10 samples)
% (pos. gains/neg. losses - threshold 0.1)
100 80 60 40 20 0 -20 -40 -60 -80 -100
chr1 chr2 chr3 chr4 chr5 chr6 chr7 chr8 chr9 chr10 chr11 chr12 chr13 chr14 chr15 chr16 chr17 chr18 chr19 chr20 chr21 chr22
Chromosome

SPIAD (15 samples)
% (pos. gains/neg. losses - threshold 0.1)
100 80 60 40 20 0 -20 -40 -60 -80 -100
chr1 chr2 chr3 chr4 chr5 chr6 chr7 chr8 chr9 chr10 chr11 chr12 chr13 chr14 chr15 chr16 chr17 chr18 chr19 chr20 chr21 chr22
Chromosome

SPITZATYP (28 samples)
% (pos. gains/neg. losses - threshold 0.1)
100 80 60 40 20 0 -20 -40 -60 -80 -100
chr1 chr2 chr3 chr4 chr5 chr6 chr7 chr8 chr9 chr10 chr11 chr12 chr13 chr14 chr15 chr16 chr17 chr18 chr19 chr20 chr21 chr22
Chromosome

SPITZMEL (21 samples)
% (pos. gains/neg. losses - threshold 0.1)
100 80 60 40 20 0 -20 -40 -60 -80 -100
chr1 chr2 chr3 chr4 chr5 chr6 chr7 chr8 chr9 chr10 chr11 chr12 chr13 chr14 chr15 chr16 chr17 chr18 chr19 chr20 chr21 chr22
Chromosome

SPITZNV (22 samples)
% (pos. gains/neg. losses - threshold 0.1)
100 80 60 40 20 0 -20 -40 -60 -80 -100
chr1 chr2 chr3 chr4 chr5 chr6 chr7 chr8 chr9 chr10 chr11 chr12 chr13 chr14 chr15 chr16 chr17 chr18 chr19 chr20 chr21 chr22
Chromosome

SWN (32 samples)
% (pos. gains/neg. losses - threshold 0.1)
100 80 60 40 20 0 -20 -40 -60 -80 -100
chr1 chr2 chr3 chr4 chr5 chr6 chr7 chr8 chr9 chr10 chr11 chr12 chr13 chr14 chr15 chr16 chr17 chr18 chr19 chr20 chr21 chr22
Chromosome

TRCHFOL (7 samples)
% (pos. gains/neg. losses - threshold 0.1)
100 80 60 40 20 0 -20 -40 -60 -80 -100
chr1 chr2 chr3 chr4 chr5 chr6 chr7 chr8 chr9 chr10 chr11 chr12 chr13 chr14 chr15 chr16 chr17 chr18 chr19 chr20 chr21 chr22
Chromosome

TRCHGER (14 samples)
% (pos. gains/neg. losses - threshold 0.1)
100 80 60 40 20 0 -20 -40 -60 -80 -100
chr1 chr2 chr3 chr4 chr5 chr6 chr7 chr8 chr9 chr10 chr11 chr12 chr13 chr14 chr15 chr16 chr17 chr18 chr19 chr20 chr21 chr22
Chromosome

TRCHILM (9 samples)
% (pos. gains/neg. losses - threshold 0.1)
100 80 60 40 20 0 -20 -40 -60 -80 -100
chr1 chr2 chr3 chr4 chr5 chr6 chr7 chr8 chr9 chr10 chr11 chr12 chr13 chr14 chr15 chr16 chr17 chr18 chr19 chr20 chr21 chr22
Chromosome

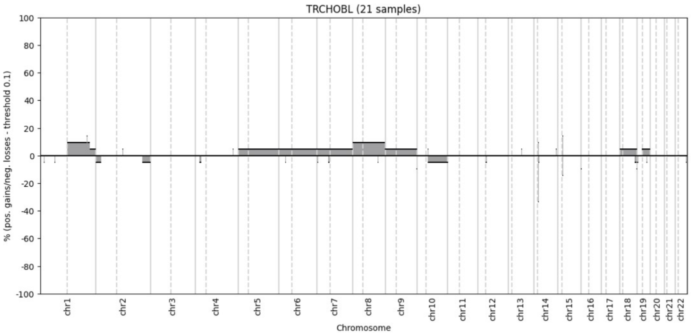

TRCHOBL (21 samples)
% (pos. gains/neg. losses - threshold 0.1)
100
80
60
40
20
0
-20
-40
-60
-80
-100
chr1 chr2 chr3 chr4 chr5 chr6 chr7 chr8 chr9 chr10 chr11 chr12 chr13 chr14 chr15 chr16 chr17 chr18 chr19 chr20 chr21 chr22
Chromosome


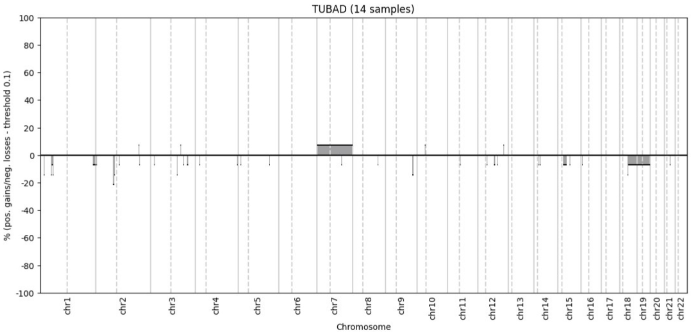

TUBAD (14 samples)
% (pos. gains/neg. losses - threshold 0.1)
100
80
60
40
20
0
-20
-40
-60
-80
-100
chr1 chr2 chr3 chr4 chr5 chr6 chr7 chr8 chr9 chr10 chr11 chr12 chr13 chr14 chr15 chr16 chr17 chr18 chr19 chr20 chr21 chr22
Chromosome


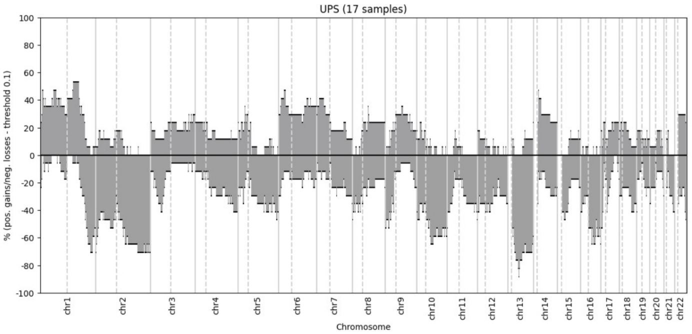

UPS (17 samples)
% (pos. gains/neg. losses - threshold 0.1)
100
80
60
40
20
0
-20
-40
-60
-80
-100
chr1 chr2 chr3 chr4 chr5 chr6 chr7 chr8 chr9 chr10 chr11 chr12 chr13 chr14 chr15 chr16 chr17 chr18 chr19 chr20 chr21 chr22
Chromosome


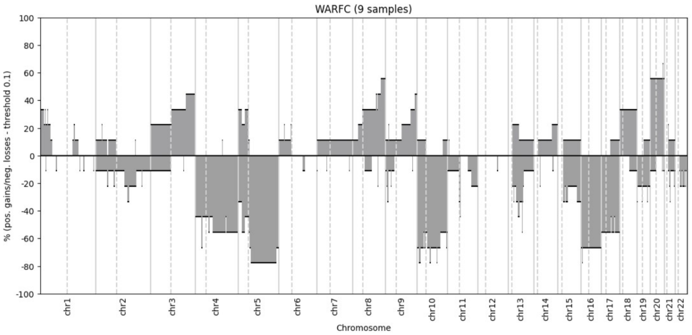

WARFC (9 samples)
% (pos. gains/neg. losses - threshold 0.1)
100
80
60
40
20
0
-20
-40
-60
-80
-100
chr1 chr2 chr3 chr4 chr5 chr6 chr7 chr8 chr9 chr10 chr11 chr12 chr13 chr14 chr15 chr16 chr17 chr18 chr19 chr20 chr21 chr22
Chromosome

### Supplementary Figure 5.

Copy number variation load in Spitz nevus, atypical Spitz tumor and Spitz melanoma (upper panel). CNV plots of three atypical Spitz tumors (left panels) and Spitz melanomas (right panels) exhibiting homozygous deletion of the chromosomal region spanning CDKN2A/B.

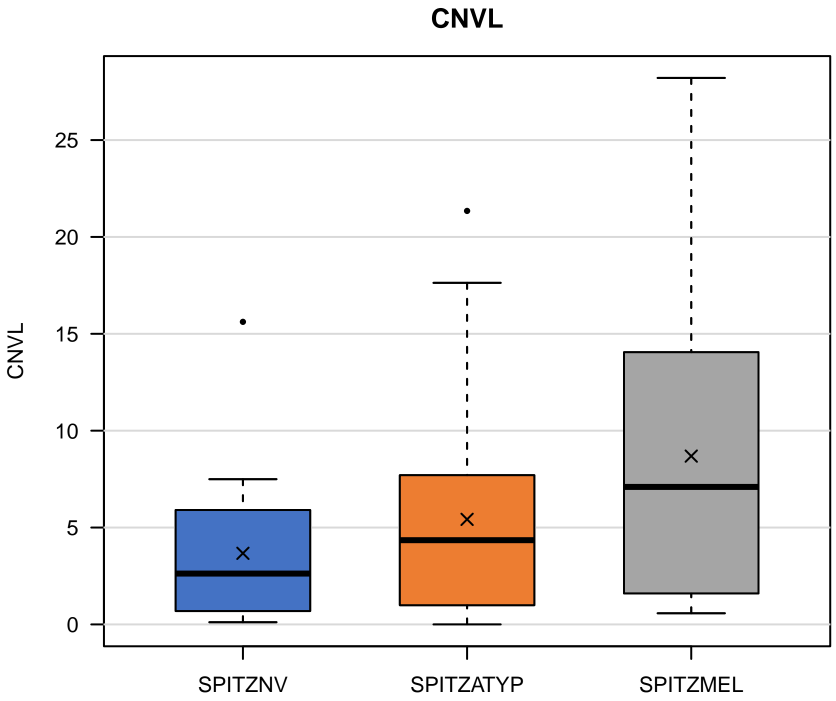

CNVL
CNVL
25
20
15
10
5
0
SPITZNV
SPITZATYP
SPITZMEL


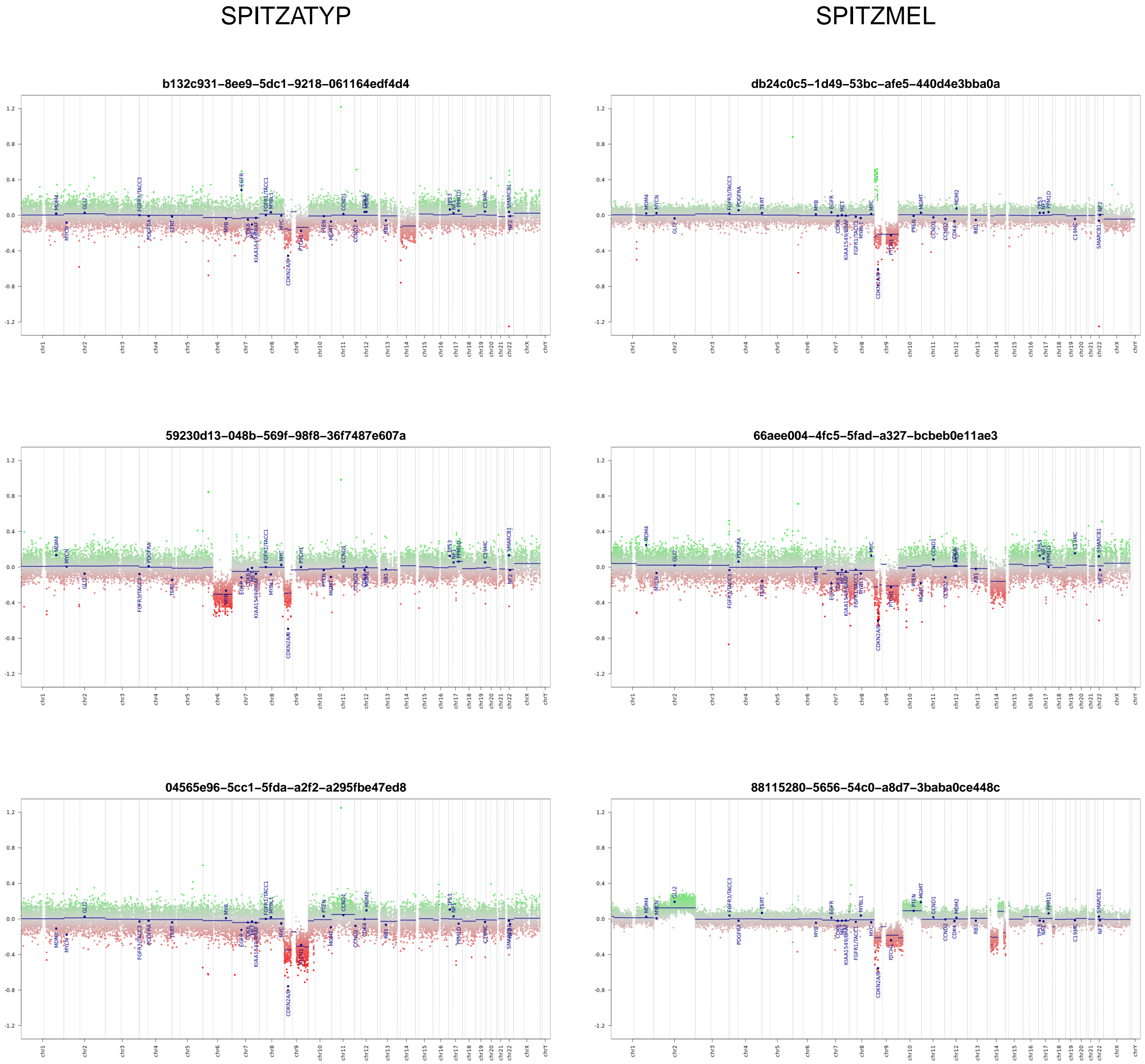

SPITZATYP
SPITZMEL

b132c931–8ee9–5dc1–9218–061164edf4d4
1.2 0.8 0.4 0.0 -0.4 -0.8 -1.2
MDM4 MYCN GLI2 FGFR3/TACC3 PDGFRA TERT MYB EGFR CDK6 MET KIAA1549/BRAF FGFR1/TACC1 MYBL1 MYC CDKN2A/B PTCH1 PTEN MGMT CCND1 CCND2 CDK4 MDM2 RB1 TP53 NF1 PPM1D C19MC SMARCB1 NF2
chr1 chr2 chr3 chr4 chr5 chr6 chr7 chr8 chr9 chr10 chr11 chr12 chr13 chr14 chr15 chr16 chr17 chr18 chr19 chr20 chr21 chr22 chrX chrY

db24c0c5–1d49–53bc–afe5–440d4e3bba0a
1.2 0.8 0.4 0.0 -0.4 -0.8 -1.2
MDM4 MYCN GLI2 FGFR3/TACC3 PDGFRA TERT MYB EGFR CDK6 MET KIAA1549/BRAF FGFR1/TACC1 MYBL1 MYC CDKN2A/B PTCH1 PTEN MGMT CCND1 CCND2 CDK4 MDM2 RB1 TP53 NF1 PPM1D C19MC SMARCB1 NF2
chr1 chr2 chr3 chr4 chr5 chr6 chr7 chr8 chr9 chr10 chr11 chr12 chr13 chr14 chr15 chr16 chr17 chr18 chr19 chr20 chr21 chr22 chrX chrY

59230d13–048b–569f–98f8–36f7487e607a
1.2 0.8 0.4 0.0 -0.4 -0.8 -1.2
MDM4 MYCN GLI2 FGFR3/TACC3 PDGFRA TERT MYB EGFR CDK6 MET KIAA1549/BRAF FGFR1/TACC1 MYBL1 MYC CDKN2A/B PTCH1 PTEN MGMT CCND1 CCND2 CDK4 MDM2 RB1 TP53 NF1 PPM1D C19MC SMARCB1 NF2
chr1 chr2 chr3 chr4 chr5 chr6 chr7 chr8 chr9 chr10 chr11 chr12 chr13 chr14 chr15 chr16 chr17 chr18 chr19 chr20 chr21 chr22 chrX chrY

66aee004–4fc5–5fad–a327–bcbeb0e11ae3
1.2 0.8 0.4 0.0 -0.4 -0.8 -1.2
MDM4 MYCN GLI2 FGFR3/TACC3 PDGFRA TERT MYB EGFR CDK6 MET KIAA1549/BRAF FGFR1/TACC1 MYBL1 MYC CDKN2A/B PTCH1 PTEN MGMT CCND1 CCND2 CDK4 MDM2 RB1 TP53 NF1 PPM1D C19MC SMARCB1 NF2
chr1 chr2 chr3 chr4 chr5 chr6 chr7 chr8 chr9 chr10 chr11 chr12 chr13 chr14 chr15 chr16 chr17 chr18 chr19 chr20 chr21 chr22 chrX chrY

04565e96–5cc1–5fda–a2f2–a295fbe47ed8
1.2 0.8 0.4 0.0 -0.4 -0.8 -1.2
MDM4 MYCN GLI2 FGFR3/TACC3 PDGFRA TERT MYB EGFR CDK6 MET KIAA1549/BRAF FGFR1/TACC1 MYBL1 MYC CDKN2A/B PTCH1 PTEN MGMT CCND1 CCND2 CDK4 MDM2 RB1 TP53 NF1 PPM1D C19MC SMARCB1 NF2
chr1 chr2 chr3 chr4 chr5 chr6 chr7 chr8 chr9 chr10 chr11 chr12 chr13 chr14 chr15 chr16 chr17 chr18 chr19 chr20 chr21 chr22 chrX chrY

88115280–5656–54c0–a8d7–3baba0ce448c
1.2 0.8 0.4 0.0 -0.4 -0.8 -1.2
MDM4 MYCN GLI2 FGFR3/TACC3 PDGFRA TERT MYB EGFR CDK6 MET KIAA1549/BRAF FGFR1/TACC1 MYBL1 MYC CDKN2A/B PTCH1 PTEN MGMT CCND1 CCND2 CDK4 MDM2 RB1 TP53 NF1 PPM1D C19MC SMARCB1 NF2
chr1 chr2 chr3 chr4 chr5 chr6 chr7 chr8 chr9 chr10 chr11 chr12 chr13 chr14 chr15 chr16 chr17 chr18 chr19 chr20 chr21 chr22 chrX chrY

### Supplementary Figure 6.

Relationship between estimated tumor cell content and classifier prediction in the validation cohort (n=274). (A) Proportion of cases reaching a prediction at the 0.9 score threshold as a function of estimated tumor cell content. (B) Individual calibrated classifier scores versus tumor cell content. Green and red points indicate scores above and below 0.9, respectively.

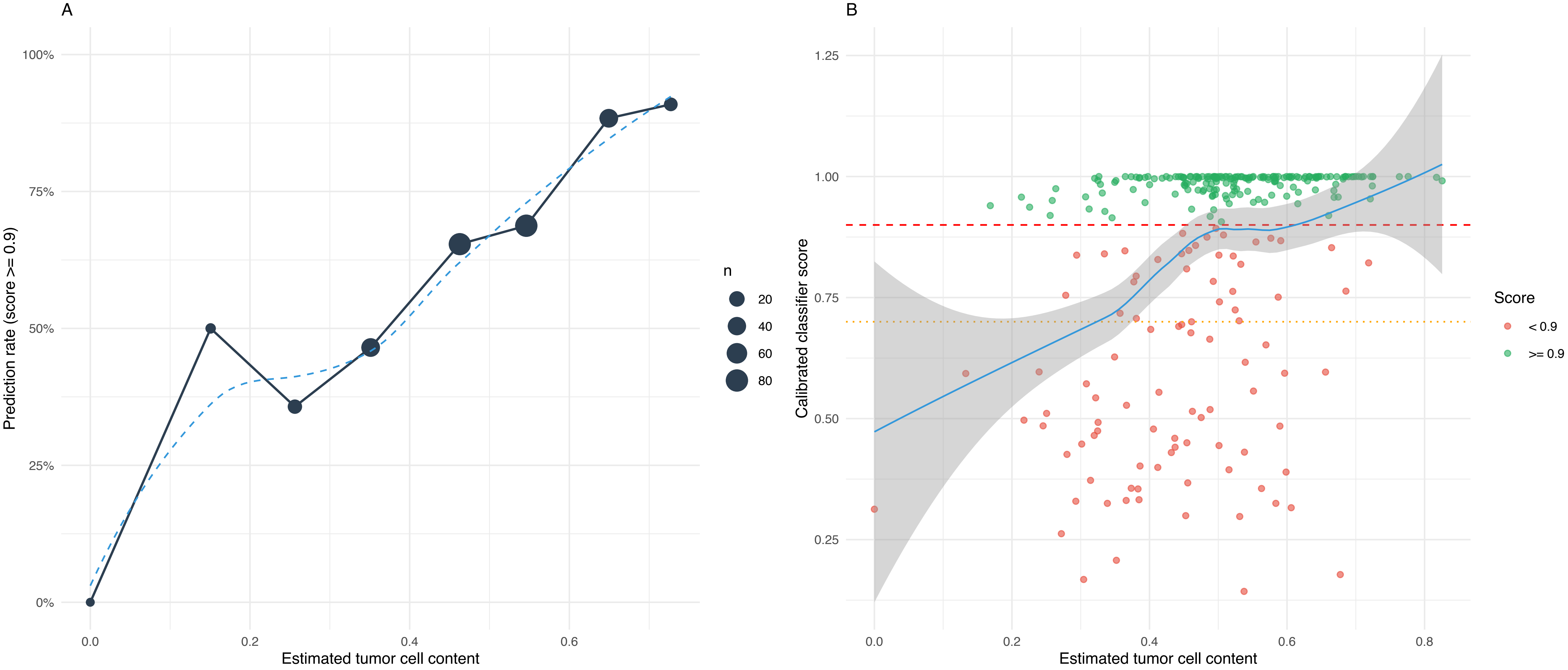

A
Prediction rate (score >= 0.9)
100%
75%
50%
25%
0%
0.0
0.2
0.4
0.6
Estimated tumor cell content
n
20
40
60
80
B
Calibrated classifier score
1.25
1.00
0.75
0.50
0.25
0.0
0.2
0.4
0.6
0.8
Estimated tumor cell content
Score
< 0.9
>= 0.9

### Supplementary Tables

The supplementary tables are separate Excel files.

Supplementary table 1. Tumor types and abbreviations of all 1588 samples included in the reference set. Distinct composite methylation groups are shown.

Supplementary table 2. Description of the methylation classes

Supplementary table 3. Original diagnosis of 274 cases in the validation set and prediction of the v10.1 skin tumor classifier.

Supplementary table 4. Copy number variation in samples from the reference set and copy number variation loads for the samples.

Supplementary table 5. Gene-level copy number variation in the 1,588 samples of the reference set. The values are log2 ratios for 29 gene loci, derived from the methylation array data. The methylation class and the tumor type of each sample are given.
